# Cumulative antibiotic burden before CAR T-cell therapy is associated with inferior outcomes and immune toxicity

**DOI:** 10.64898/2026.12.08.26369980

**Authors:** Patrick Flaherty, Francesco Peracchi, Fei Gao, Julian Munoz, Molly Briggs, Karyn Tindbaek, Melissa Ancheta, Jordan Gauthier, Andrew J Portuguese, Noam E Kopmar, Lawrence Fong, Ryan D Cassaday, Andrew J Cowan, David Fredricks, Armin Rashidi, Kate Markey, Emily C Liang, Joshua A Hill

## Abstract

Pre-infusion antibiotic exposure has been associated with adverse outcomes after CAR T-cell therapy (CAR-T), potentially because disruption of the intestinal microbiome alters immune signaling by microbial metabolites and antigens. We retrospectively analyzed adults receiving CAR-T for acute lymphoblastic leukemia, non-Hodgkin lymphoma, chronic lymphocytic leukemia, and multiple myeloma between July 2013 and December 2024. We classified intravenous vancomycin, third/fourth-generation cephalosporins, piperacillin-tazobactam, and carbapenems as broad-spectrum antibiotics and incorporated into analyses as a binary variable or a novel application of a composite metric combining antibiotic spectrum and duration (days of antibiotic spectrum coverage [DASC]) for the 28 days before or 14 days after infusion. We evaluated associations with overall survival, progression, cytokine release syndrome (CRS), immune effector cell-associated neurotoxicity syndrome (ICANS), and CAR-T expansion and persistence. Among 440 patients, 23% received selected broad-spectrum antibiotics pre-CAR-T. Exposure before CAR-T was associated with increased hazard of death (adjusted hazard ratio [aHR], 1.94; 95% CI, 1.33-2.83; p<0.001) and progression (aHR, 1.48; 95% CI, 1.07-2.03; p=0.017), and increased odds of CRS (adjusted odds ratio [aOR], 3.05; 95% CI, 1.59-6.29; p=0.001) and ICANS (aOR, 1.89; 95% CI, 1.14-3.12; p=0.013). Intermediate and/or high pre-CAR-T DASC groups showed similar associations, except for ICANS. No clear associations with CAR-T expansion or persistence were observed. This study builds on prior evidence by incorporating a broader patient population, unique assessment of cumulative antibiotic exposure, and evaluation of antibiotic exposure on CAR-T cell kinetics. These data reinforce the rationale for antimicrobial stewardship when clinically appropriate and for evaluation of microbiome-directed interventions.

## INTRODUCTION

Despite the rapid progress made developing chimeric antigen receptor-modified T cell (CAR-T) immunotherapy for hematologic malignancies,^1-13^ CAR-T still has variable response rates, and many early responders will go on to relapse or progress. Additionally, immune-mediated toxicities such as cytokine release syndrome (CRS) and immune effector cell-associated neurotoxicity syndrome (ICANS) affect 54-91% and 26-62% of CAR-T recipients, respectively, leading to significant morbidity and mortality.^14–19^ Consequently, there remains a need to identify mechanisms influencing CAR-T responsiveness and persistence that can be targeted to improve therapeutic efficacy, and to reduce the burden of CAR-T toxicity.

A growing number of studies have pointed towards gut microbiome dysbiosis as a potential driver of reduced efficacy and greater toxicity in immune checkpoint inhibition,^20–28^ hematopoietic cell transplant (HCT),^29–31^ and CAR-T.^31–35^ In CAR-T, exposure to antibiotics in the month before infusion, particularly with broad-spectrum antibiotics like piperacillin-tazobactam and carbapenems, has been associated with reduced overall survival (OS), reduced progression free survival (PFS), and increased incidence of ICANS in a few studies to date.^32,33,36,37^ Additionally, studies have identified several commensal anaerobic taxa including *Clostridia*, *Bifidobacterium*, *Bacteroides*, *Ruminococcus*, *Eubacterium* and *Akkermansia,* among others, to be associated with improved response rates.^32,33,36^ Peak in vivo CAR-T expansion is a correlate of response across several CAR-T products, and preclinical models suggest that microbiome modification may influence T-cell proliferative capacity and antitumor efficacy.^32,38-40^ Two ongoing phase II trials of fecal microbiota transplantation in the peri-CAR-T period may further elicit the role of the microbiome in CAR-T response.^41,42^ However, no clinical study has tested whether antibiotic exposure is associated with impaired CAR-T expansion kinetics in patients, leaving a critical mechanistic link in this pathway unexamined. In addition, prior studies have largely used dichotomous antibiotic classifications without accounting for cumulative duration or spectrum, and none have examined the post-CAR-T period despite frequent empiric antibiotic use during CRS.^43^ The days of antibiotic spectrum coverage (DASC) score quantifies antibiotic duration and spectrum, and has not been applied in studies of intestinal microbial disruption and CAR-T outcomes.^44^

In this study, we evaluated associations between pre- and post-CAR-T antibiotic exposure, using both a binary exposure variable for selected broad-spectrum agents and DASC score strata, and clinical outcomes including OS, progression, non-relapse mortality (NRM), CRS, ICANS, and CAR-T expansion and persistence kinetics.

## METHODS

### Study design

We performed a retrospective study of patients who received CAR-T targeting CD19 or BCMA for non-Hodgkin lymphoma (NHL), B-cell acute lymphoblastic leukemia (B-ALL), chronic lymphocytic leukemia (CLL), or multiple myeloma (MM) at Fred Hutchinson Cancer Center (Fred Hutch) between July 2013 and December 2024. We included patients whose clinical data had been previously captured as part of investigational CAR-T protocols (**Table S1**) or preexisting clinical databases. Only a patient’s first CAR-T infusion was included.

### Cellular Therapy and Supportive Care

Lymphodepletion chemotherapy was administered per product-specific guidelines, with most patients receiving fludarabine and cyclophosphamide. Treatment with tocilizumab and/or corticosteroids was considered for patients with grade ≥2 CRS and/or ICANS at the discretion of treating providers, and approaches may have changed over time.

### Antibiotic practices and exposure classification

Per institutional guidelines, patients with severe neutropenia (ANC <500 cells/mm³) received levofloxacin and fluconazole prophylaxis, or alternative agents if contraindicated, until neutrophil recovery. Trimethoprim 160 mg/sulfamethoxazole 800 mg twice a day for two days each week was recommended from time of neutrophil recovery until ≥6 months after CAR-T. For patients with fever, with or without neutropenia, empiric antibiotics were recommended with cefepime as the preferred frontline agent.

To classify patients by antibiotic exposure, we considered the 28 days before CAR-T infusion and the 14 days following CAR-T infusion as two distinct exposure intervals. We categorized any exposure to third and fourth-generation cephalosporins^45^, piperacillin/tazobactam^32,33,36,37^, vancomycin^46^, or carbapenems^32,33,36,37^ as exposure to selected broad-spectrum agents. Third- and fourth-generation cephalosporins were included based on previously reported microbiome effects^45^ and preferential use as empiric therapy at our institution. Similarly, intravenous vancomycin can impact the microbiome through biliary excretion and has been associated with reduced gut microbial diversity.^46-48^ A single administration of any antibiotic was sufficient to classify a patient as exposed. Using a previously described system, we calculated DASC scores by multiplying the number of categories of clinically relevant pathogens covered by a specific antibiotic by the number of days exposed to the antibiotic, and then summing the scores from each antibiotic a patient received during an interval of time.^44^ For example, cefepime has an antibiotic spectrum coverage score of 7; thus, a 7-day course of cefepime yields a DASC score of 49 (7 × 7 days). DASC scores were categorized into four groups based on a DASC of 0 or tertiles among those >0.

### Clinical definitions

Time to OS, progression, and NRM were defined as the number of days from CAR-T infusion to death by any cause, disease relapse or progression, and death in the absence of prior relapse or progression, respectively. CRS and ICANS severity grading were obtained from clinical and study databases and based on the American Society for Transplantation and Cellular Therapy (ASTCT) consensus criteria or as defined by protocols for patients treated prior to these criteria.^49^ Peak CAR-T expansion was defined as the highest CAR-T transgene copies/μg DNA measured by polymerase chain reaction (PCR), or CD4+ or CD8+ CAR-T cell counts/µL measured by flow cytometry, between days 10 and 14 after infusion.^50^

### Data collection and statistical analysis

Patient demographic and clinical information were obtained from electronic medical records and preexisting clinical and investigational databases. We report descriptive statistics for baseline demographic and clinical characteristics, and pre- and post-CAR-T antibiotic class exposures and DASC scores. We used Cox proportional hazard models to estimate associations of pre- and post-CAR-T exposure to selected antibiotics and DASC scores with the hazard of death, progression, and NRM. Cox proportional hazard models with restricted cubic splines were used to assess potential nonlinear associations between continuous pre-CAR-T DASC scores and the risk of death and progression, with knots at the 5^th^, 25^th^, 50^th^, 75^th^, and 95^th^ percentile DASC scores. We created Kaplan-Meier curves to visualize OS and cumulative incidence curves to visualize progression and NRM, with NRM and progression treated as competing risks, respectively. For all time-to-event analyses that included post-CAR-T antibiotic exposure (binary exposure or DASC score) as an independent variable, analyses were landmarked at day 14 post-CAR-T infusion to avoid immortal time bias.

We used logistic regression models to estimate associations of pre-CAR-T exposure to selected antibiotics and DASC score group with the odds of developing CRS, ICANS and high-grade CRS and ICANS after CAR-T. We used linear regression models to analyze associations of pre-CAR-T exposure to selected antibiotics and DASC score with log_10_ transformed peak CAR-T transgene copies/μg DNA, CD4+ and CD8+ CAR-T cells/µL, respectively. Longitudinal CAR-T persistence from days 28-180 (±10) after infusion was modeled using linear mixed-effects regression with log_10_ CAR-T transgene copies/µg DNA as the outcome, natural cubic splines for time (3 degrees of freedom), and a patient-level random intercept. Differences in persistence trajectories by pre-CAR-T selected antibiotic exposure and DASC score were assessed using a likelihood ratio test comparing adjusted models with and without the time-by-exposure interaction. For all log_10_ transformations of CAR-T counts, values of 0 were set to 0.001 before transformation.

Variables included in Cox proportional hazard, logistic regression, linear regression, and linear mixed-effects core models were selected a priori based on clinical relevance and included age, underlying malignancy and CAR-T product, Eastern Cooperative Group Performance Status (ECOG PS) ≥2, prior lines of therapy, and pre-lymphodepletion lactate dehydrogenase (LDH). Only patients with complete data for these core covariates were included in the study. For models evaluating post-CAR-T selected antibiotic exposure or post-CAR-T DASC group as the primary exposure, the corresponding pre-CAR-T exposure (selected antibiotics or DASC score) was additionally considered as a covariate. Models evaluating peak CAR-T expansion and CAR-T persistence also considered CAR-T infusion dose and receipt of corticosteroids within days 0-9 post-CAR-T. Sensitivity analyses incorporating additional variables of interest in adjusted models (pre-CAR-T bacteremia, C-reactive protein [CRP], ferritin, neutropenia, infusion before vs after 2018 (commercial adoption of CAR-T), high-risk disease [defined in Supplement], bridging therapy, prior auto-HCT, prior allo-HCT, sex, and anakinra prophylaxis [CRS/ICANS only]) were performed for OS, progression, CRS, and ICANS. Each sensitivity model added one covariate to the core model and used complete cases for its included variables.

Statistical analyses were performed using R version 4.4.1 (2024-06-14 UCRT). Figures were generated in R using the ggplot2 package.

## RESULTS

### Participant and Treatment Characteristics

We analyzed 440 adults who received CAR-T at Fred Hutch between July 2013 and December 2024, including 76 patients (17%) with ALL, 49 (11%) with CLL, 134 (31%) with MM, and 181 (41%) with NHL. The median age at CAR-T infusion was 61 years (interquartile range [IQR], 53-68). Baseline demographic and clinical characteristics are detailed in **Table 1**. Patients exposed to selected antibiotics before CAR-T were younger, had higher risk disease and pre-lymphodepletion CRP and ferritin, were more heavily pretreated, and were more likely to have an ECOG PS ≥2 and neutropenia before CAR-T.

**Table 1.**
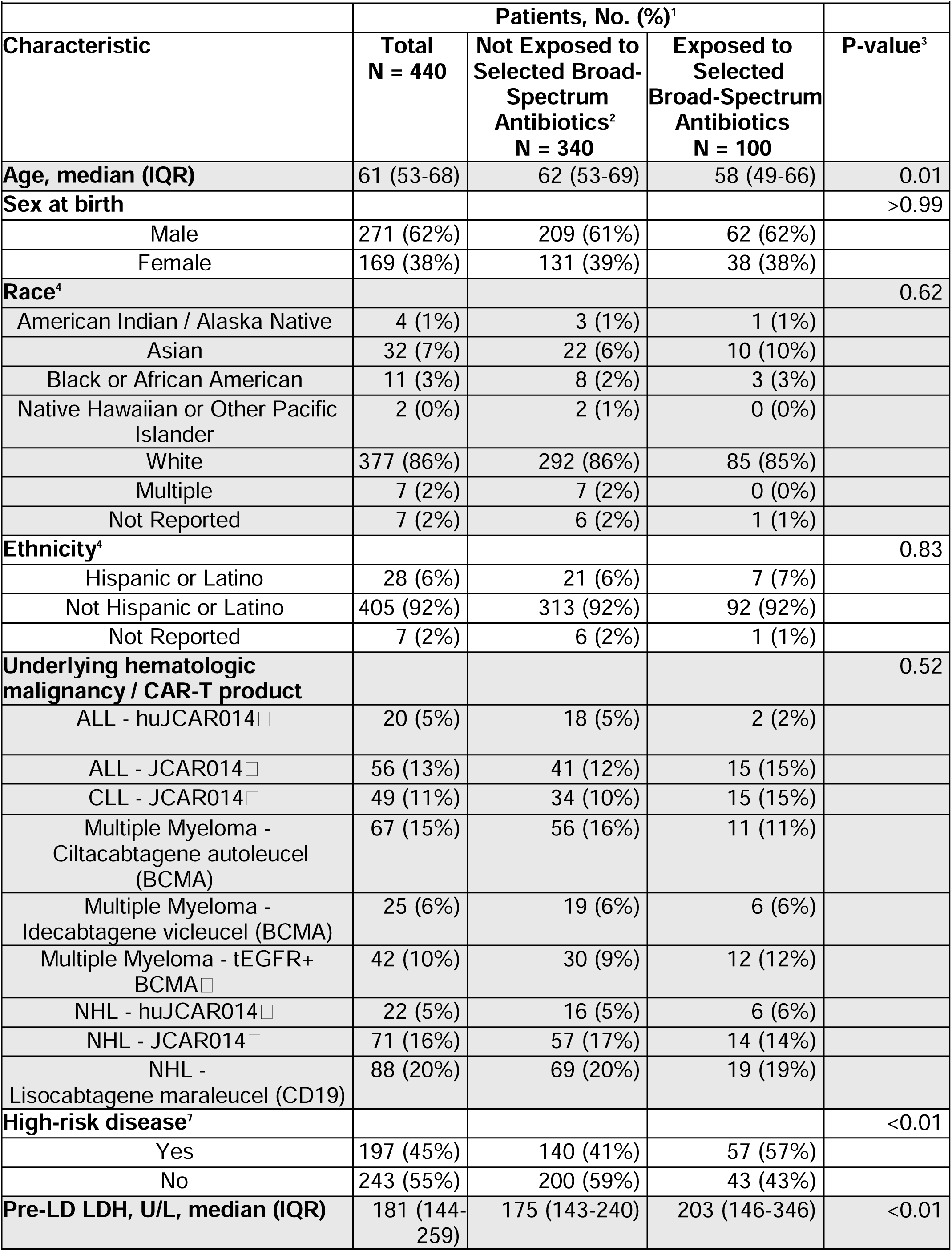
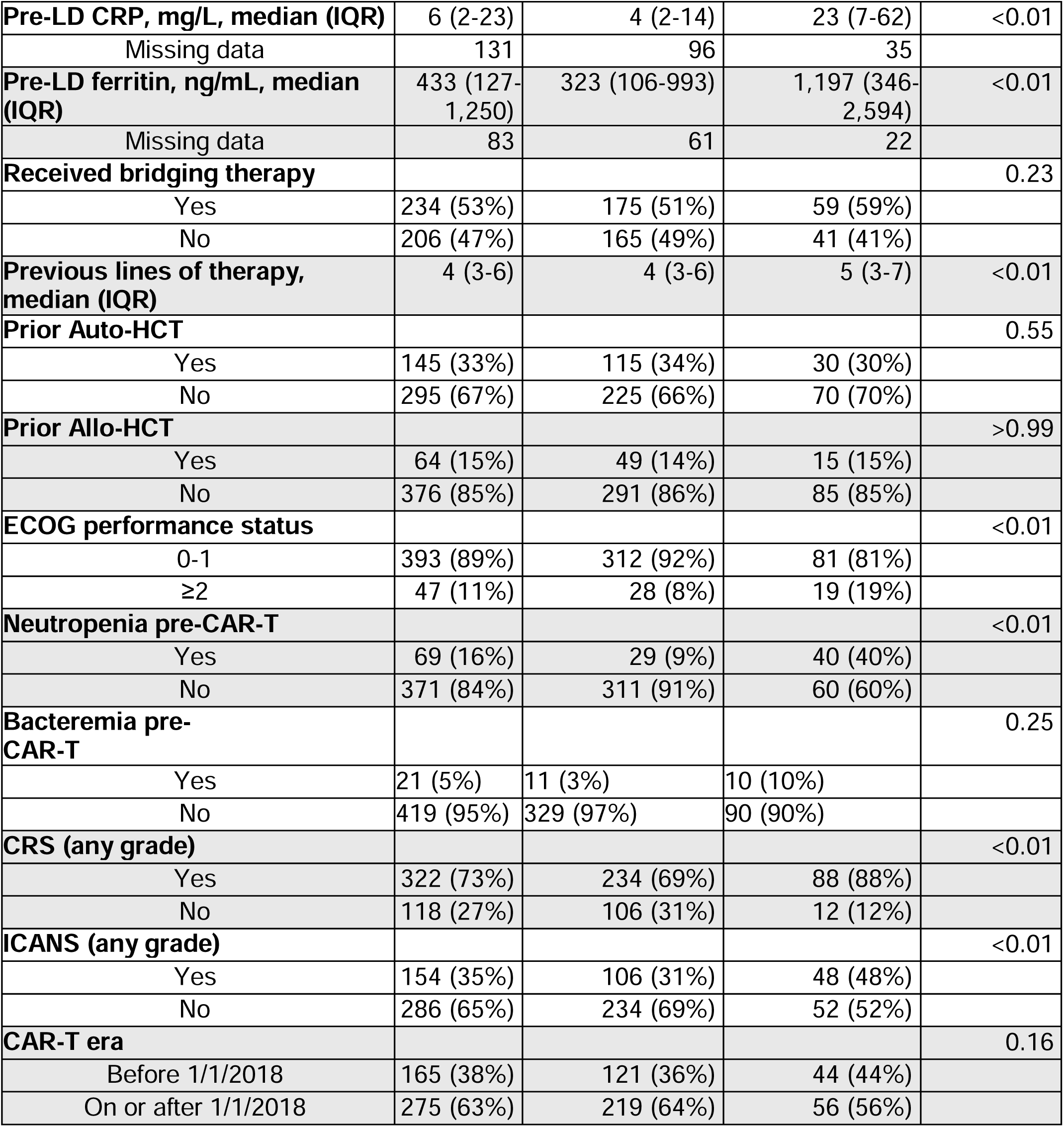
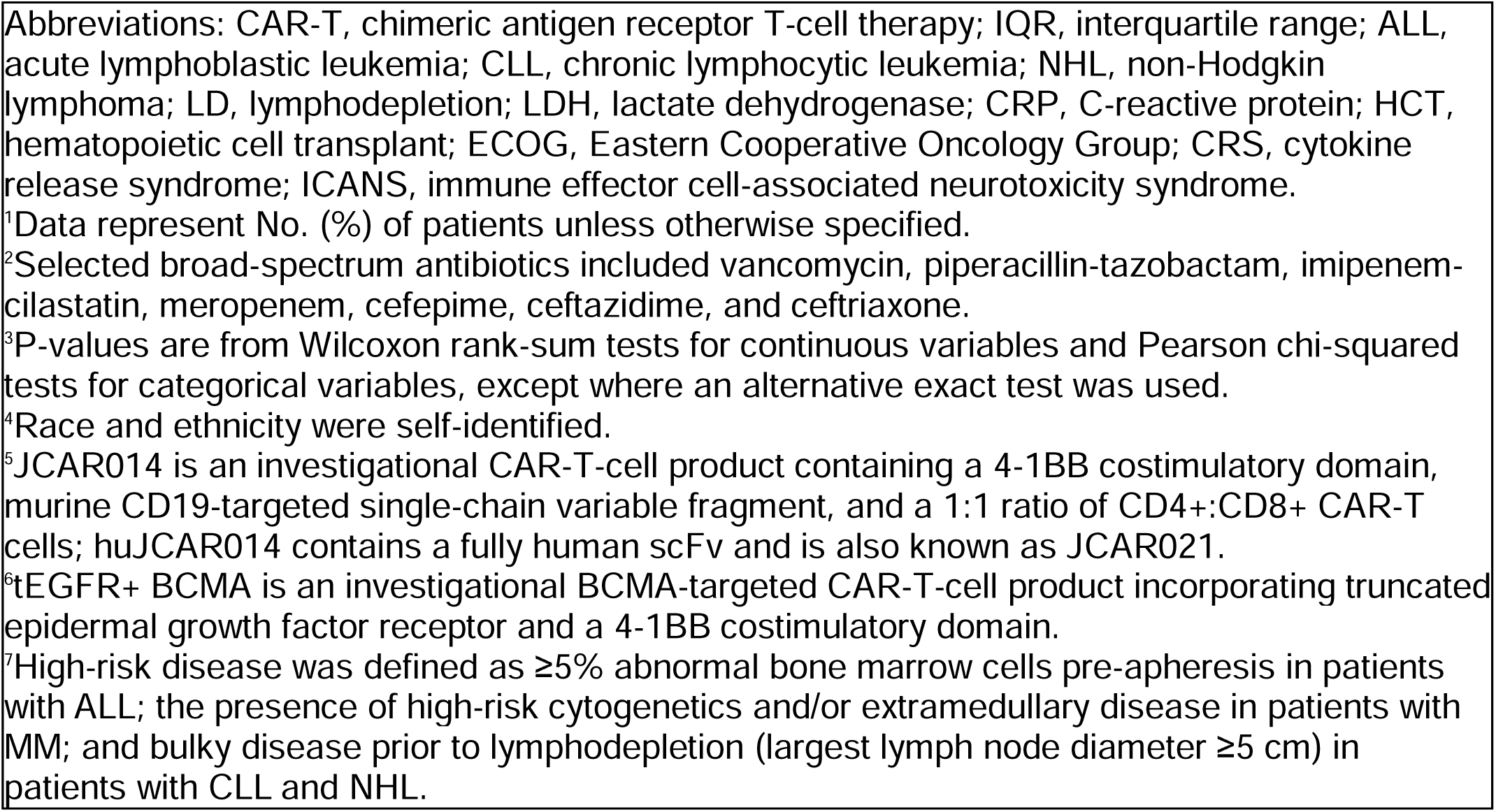
Demographic and clinical characteristics of the cohort.

### Antibiotic exposures

One hundred and ninety-seven patients (45%) were exposed to at least one antibiotic in the 28 days before CAR-T, and 396 (90%) were exposed in the 14 days following CAR-T. The most frequently administered agents included levofloxacin, cefepime, vancomycin, and third-generation cephalosporins (**Figure S1A**). Overall, 100 patients (23%) received at least one selected antibiotic during the 28 days before CAR-T, and 312 (71%) received at least one selected antibiotic during the 14 days after CAR-T (**Table 1**). Among patients with a pre-CAR-T DASC score >0, the median pre-CAR-T DASC score was 72 (IQR, 36-176); among patients with post-CAR-T DASC score >0, the median post-CAR-T DASC score was 120 (IQR,72-180) **(Figure S1B)**.

### Associations of pre-CAR-T antibiotics with OS, progression, and NRM

Among the 440 patients included, there were 131 (30%) deaths, 202 (46%) progression events, and 29 (7%) NRM events in the first year after CAR-T. Selected antibiotic exposure before CAR-T was associated with increased hazard of death (adjusted hazard ratio [aHR], 1.94; 95% confidence interval [CI], 1.33-2.83; p<0.001; **Table S2**) and increased cause-specific hazard of progression (aHR, 1.48; 95% CI, 1.07-2.03; p=0.017; **Table S3**) in multivariable analysis. There was no clear association with NRM (HR, 1.56; 95% CI,0.69-3.52; p=0.287; **Table S4**), and adjusted analyses could not be performed due to the low number of events.

Next, we evaluated these outcomes by pre-CAR-T DASC group. Patients were stratified into four groups by pre-CAR-T DASC score, reflecting tertiles among patients with DASC >0. Relative to a DASC score of zero, those in the intermediate and high DASC groups had more than a two-fold higher hazard of death (aHR, 2.39; 95% CI, 1.47–3.87; p<0.001 and aHR, 2.24; 95% CI, 1.39–3.59; p<0.001, respectively), whereas the low DASC group was not associated with an increased hazard of death **(Table S5)**. Similarly, the intermediate and high DASC score groups had increased cause-specific hazard of progression in multivariable analysis (aHR, 1.70; 95% CI, 1.14-2.54; p=0.009 and aHR, 1.72; 95% CI, 1.16-2.54; p=0.007, respectively) and NRM in univariable analysis (HR, 4.12; 95% CI, 1.62-10.50; p=0.003 and HR, 3.29; 95% CI, 1.25-8.66; p=0.016, respectively), while the low DASC group did not differ significantly for either outcome compared to patients with a DASC score of zero **(Tables S6 and S7)**. Multivariable Cox proportional hazard models with restricted cubic splines revealed positive associations between increasing pre-CAR-T DASC score (continuous) and increasing hazard of death and cause-specific hazard of progression up to a DASC score of around 60-80; however, the association appeared to plateau after this point (**Figure 1**).

**Figure 1.**
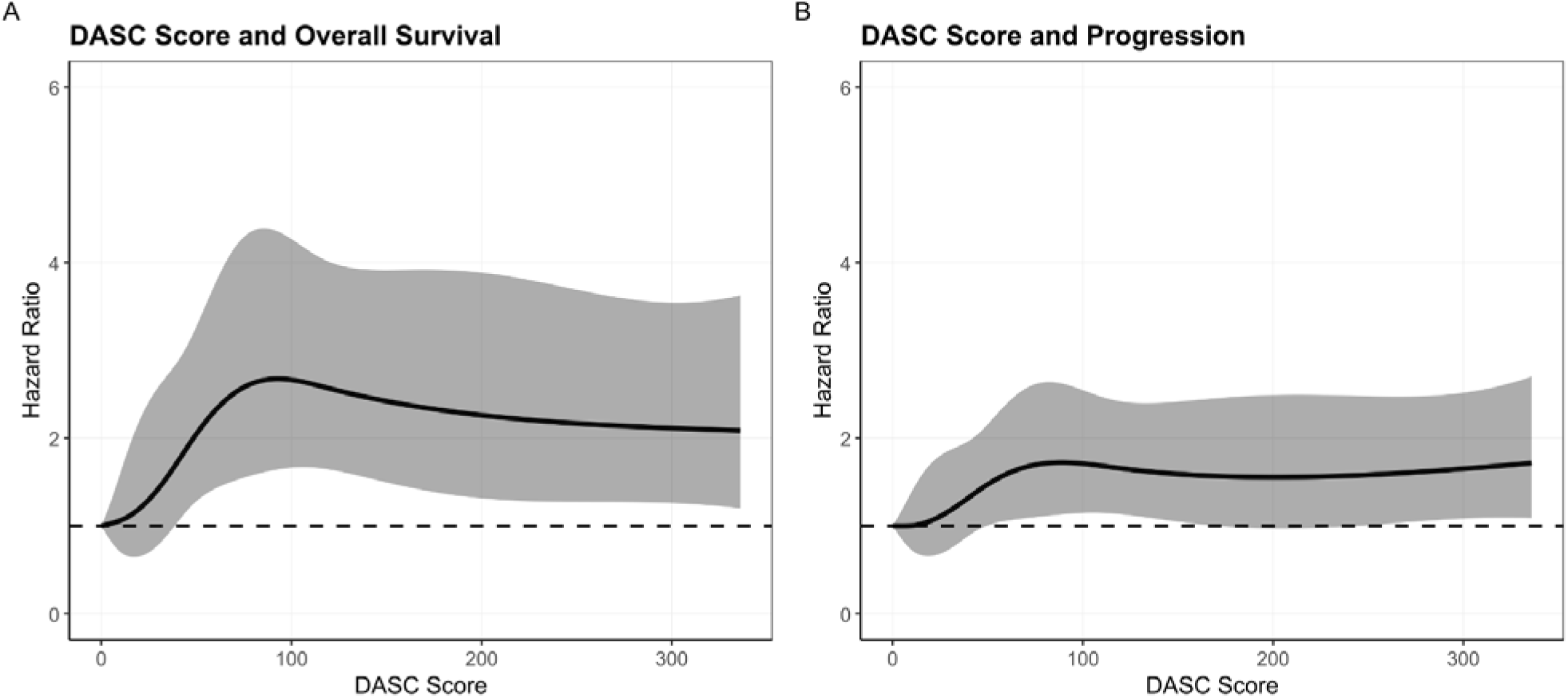
Restricted cubic spline analyses of continuous DASC score and associations with overall survival and progression following CAR-T therapy *Curved lines depict death (A) and progression (B) hazard ratios over DASC score. Shaded regions represent 95% confidence intervals. The dashed line depicts the reference hazard ratio (1) for DASC score = 0*.

Kaplan-Meier and cumulative incidence curves for OS, progression, and NRM stratified by pre-CAR-T selected antibiotic exposure and DASC score are shown in **Figure 2**. Forest plots depicting adjusted hazard ratios of the association between pre-CAR-T selected antibiotic exposure and DASC scores and overall survival and progression are in **Figure 3**.

**Figure 2.**
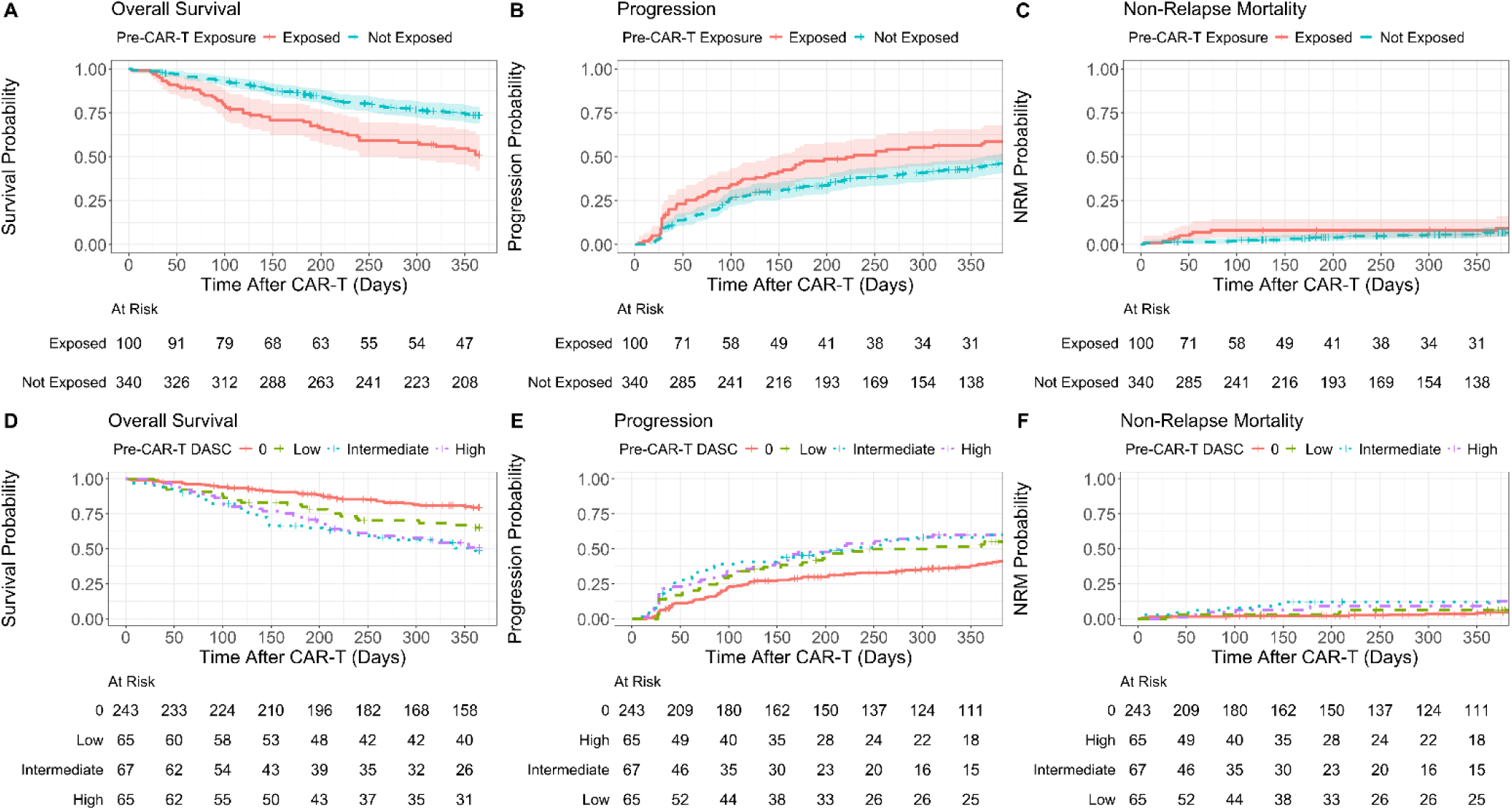
Associations of pre-CAR-T antibiotic exposure with overall survival, progression, and non-relapse mortality A-F. Kaplan-Meier curves depict overall survival **(A, D)** and cumulative incidence curves depict progression **(B, E)** and non-relapse mortality **(C, F)** in the first year following CAR-T infusion, stratified by selected broad-spectrum antibiotic exposure **(A-C)** and DASC score group **(D-F)** within 28 days before CAR-T. In panels **A-C**, red denotes patients exposed to selected broad-spectrum antibiotics and blue denotes those not exposed. Shaded regions depict 95% confidence intervals. In panels **D-F**, red depicts DASC score of zero, green depicts low DASC score, blue depicts intermediate DASC score, and purple depicts high DASC score. Patients were stratified into four groups based on DASC score; DASC score = zero, DASC score between 1-46 (low), DASC score between 47-126 (intermediate), and DASC score between 127-544 (high). The DASC score ranges comprising the low, intermediate, and high groups reflect the bottom, middle, and upper tertile ranges among patients with a DASC score > 0.

**Figure 3.**
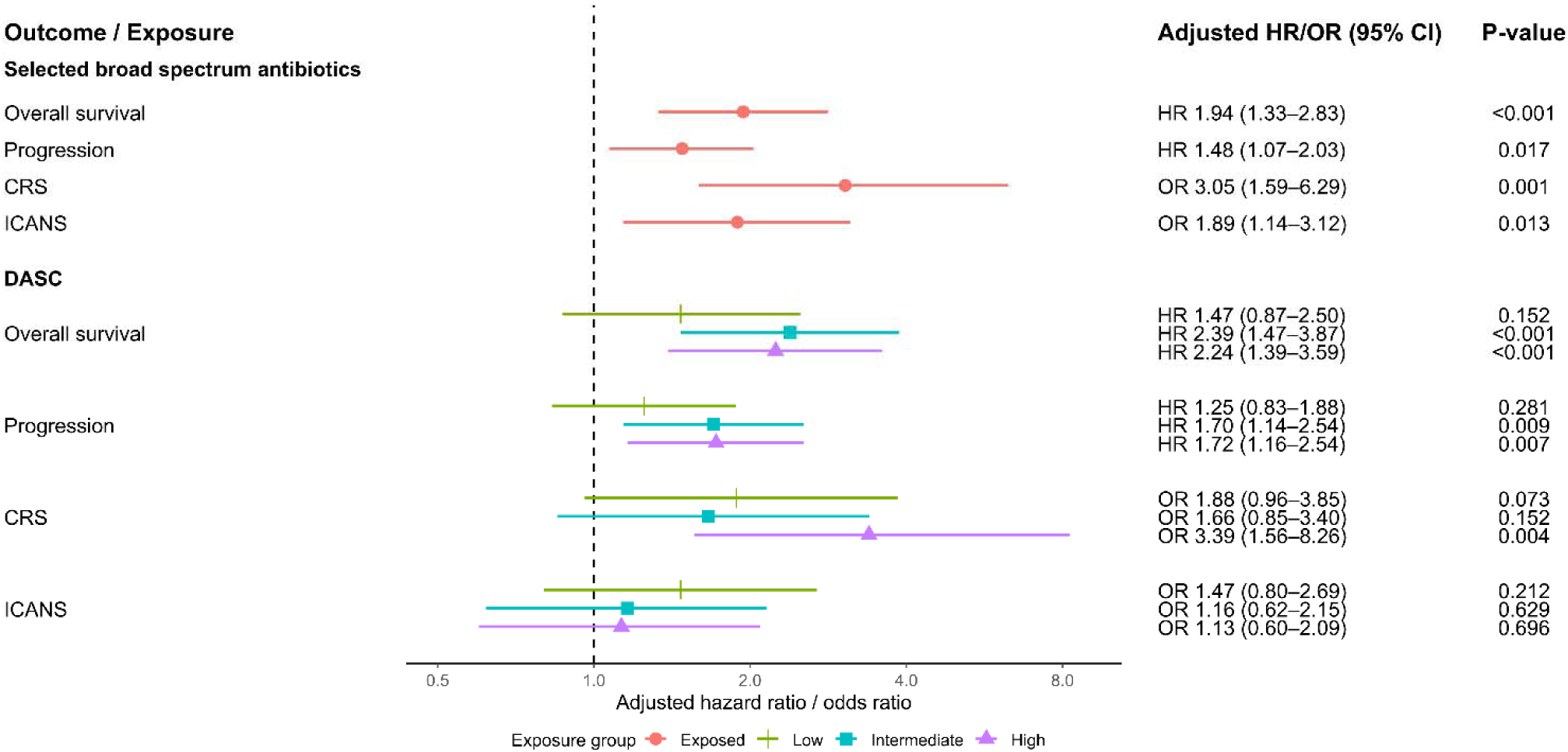
Associations between pre-CAR-T selected broad-spectrum antibiotic exposure or DASC score and overall survival, progression, CRS, and ICANS *Forest plot depicts adjusted hazard ratios and cause-specific hazard ratios for overall survival and progression, and adjusted odds ratios for CRS and ICANS. Across all hazard and odds ratio bars, red depicts exposure to selected broad-spectrum antibiotics, green depicts low DASC score group, blue depicts intermediate DASC score group, and purple depicts high DASC score group. The dashed vertical line represents the reference group (no selected broad-spectrum antibiotic exposure and DASC score of zero, respectively). For tables with complete results from univariate and multivariate models, refer to the Supplemental Results*.

### Associations of post-CAR-T antibiotics with OS, progression, and NRM

In landmark analyses starting at day +14, selected antibiotic exposure after CAR-T was not significantly associated with increased hazard of death due to any cause (aHR, 1.27; 95% CI, 0.82–1.99; p=0.288; **Table S8**) or NRM (HR, 4.13; 95% CI, 0.97-17.55; p=0.055; **Table S10**). Post-CAR-T selected antibiotic exposure was associated with a reduction in cause-specific hazard of progression (aHR, 0.67; 95% CI, 0.49-0.93; p=0.015; **Table S9**).

We evaluated the association between these same outcomes and DASC score in the 14 days after CAR-T infusion. Patients were stratified into four groups by post-CAR-T DASC score, reflecting the same ranges as the pre-CAR-T DASC score analysis for consistency. Relative to a DASC score of zero, there were no significant differences in death or progression hazard across DASC groups in Cox regression models, and NRM associations could not be estimated due to zero events in the reference group (post-CAR-T DASC of zero) **(Table S11-S13)**. Kaplan-Meier and cumulative incidence curves for OS, progression, and NRM stratified by post-CAR-T selected antibiotic exposure and DASC score are in **Figure 4**. In sensitivity analyses using post-CAR-T-specific DASC tertiles (1-89, 90-162, 163-452), the results were similar (data not shown).

**Figure 4.**
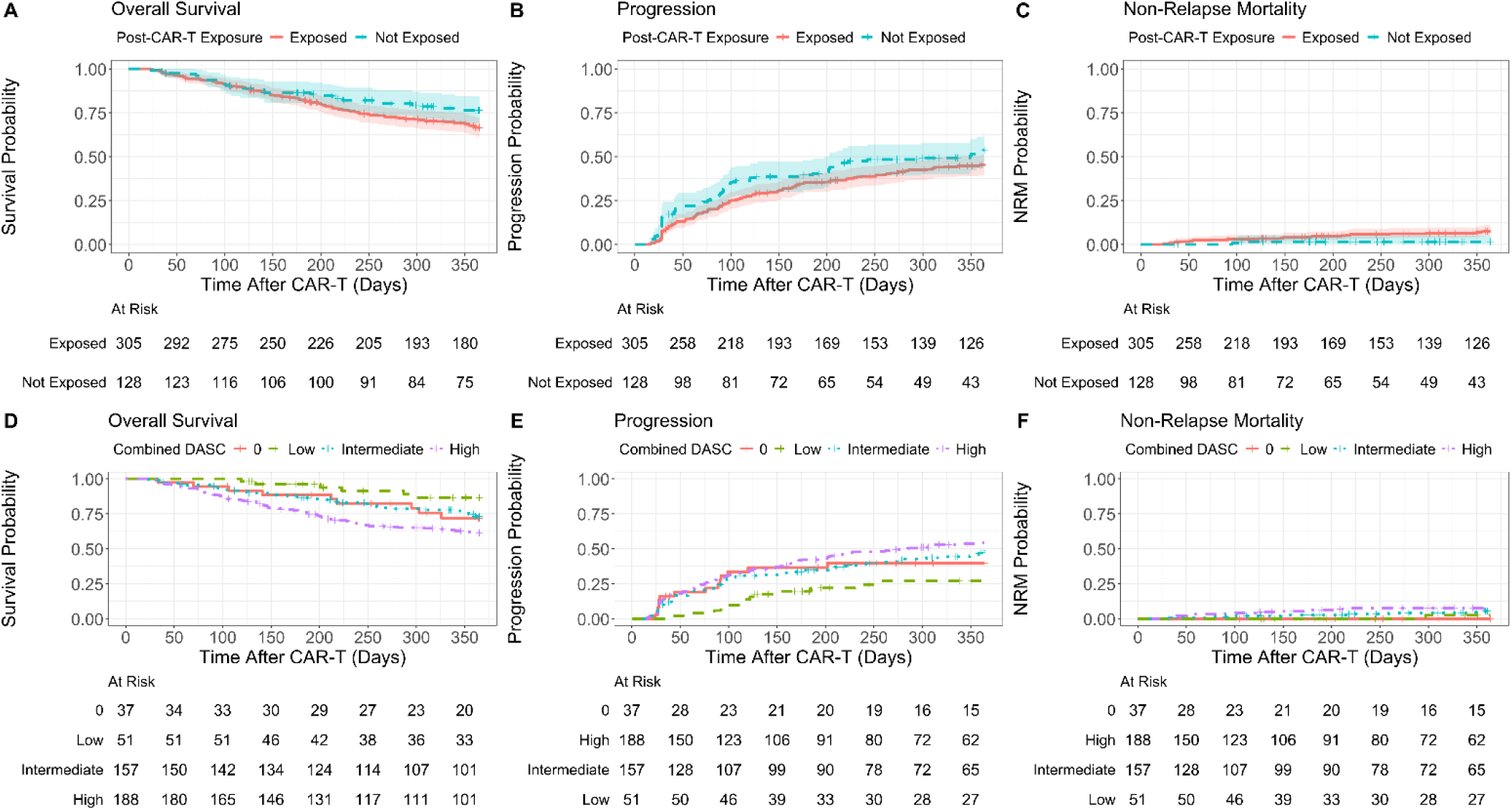
Associations of post-CAR-T antibiotic exposure with overall survival, progression, and non-relapse mortality A-F. Kaplan-Meier curves depict overall survival **(A, D)** and cumulative incidence curves depict progression **(B, E)** and non-relapse mortality **(C, F)** in the first year following CAR-T infusion, stratified by selected broad-spectrum antibiotic exposure **(A-C)** and DASC score group **(D-F)** within 14 days after CAR-T. In panels **A-C**, red denotes patients exposed to selected broad-spectrum antibiotics and blue denotes those not exposed. Shaded regions depict 95% confidence intervals. In panels **D-F**, red depicts DASC score of zero, green depicts low DASC score, blue depicts intermediate DASC score, and purple depicts high DASC score. Patients were stratified into four groups based on DASC score; DASC score = zero, DASC score between 1-46 (low), DASC score between 47-126 (intermediate), and DASC score between 127-544 (high). The DASC score ranges comprising the low, intermediate, and high groups reflect the bottom, middle, and upper tertile pre-CAR-T DASC ranges among patients with a pre-CAR-T DASC score > 0. These ranges were kept for consistency with the pre-CAR-T DASC analysis. Time-to-event analyses were landmarked at day +14 post-CAR-T infusion to prevent immortal time bias.

### Associations of pre-CAR-T antibiotics with CRS and ICANS

We next evaluated the association between selected antibiotic exposure before CAR-T infusion and rates of CRS, ICANS, and grade ≥3 CRS and ICANS using multivariable logistic regression models. In total, 322 patients (73%) developed CRS and 154 (35%) ICANS, 33 (8%) grade ≥3 CRS and 72 (16%) grade ≥3 ICANS. Selected antibiotic exposure before CAR-T was associated with increased odds of any-grade CRS (adjusted odds ratio [aOR], 3.05; 95% CI, 1.59-6.29; p=0.001; **Table S14**) and ICANS (aOR, 1.89; 95% CI, 1.14-3.12; p=0.013; **Table S16**), as well as grade ≥3 CRS (OR, 3.16; 95% CI, 1.51-6.52; p=0.002; **Table S15**) and ICANS (aOR, 2.61; 95% CI, 1.47-4.60; p<0.001; **Table S17**), although grade ≥3 CRS models were not adjusted for covariates due to the low number of events.

We next evaluated the association between pre-CAR-T DASC score and CRS, ICANS, and grade ≥3 CRS/ICANS, using the same DASC groupings as the survival analyses. The high DASC group was associated with increased odds of any-grade CRS in multivariate analysis (aOR, 3.39; 95% CI, 1.56–8.26; p=0.004) and grade ≥3 CRS in univariate analysis (OR, 2.96; 95% CI, 1.10–7.66; p=0.026). Low and high DASC groups were also associated with grade ≥3 ICANS (aOR, 2.09; 95% CI, 1.01–4.20; p=0.040 and 2.16; 95% CI, 1.05–4.34; p=0.033, respectively) (**Tables S18–S21**).

Bar plots depicting the proportion of patients with these outcomes, stratified by pre-CAR-T selected antibiotic exposure and DASC score, are depicted in **Figure 5**. Forest plots depicting adjusted hazard ratios of the association between pre-CAR-T selected antibiotic exposure and DASC scores and CRS and ICANS are in **Figure 3**.

**Figure 5.**
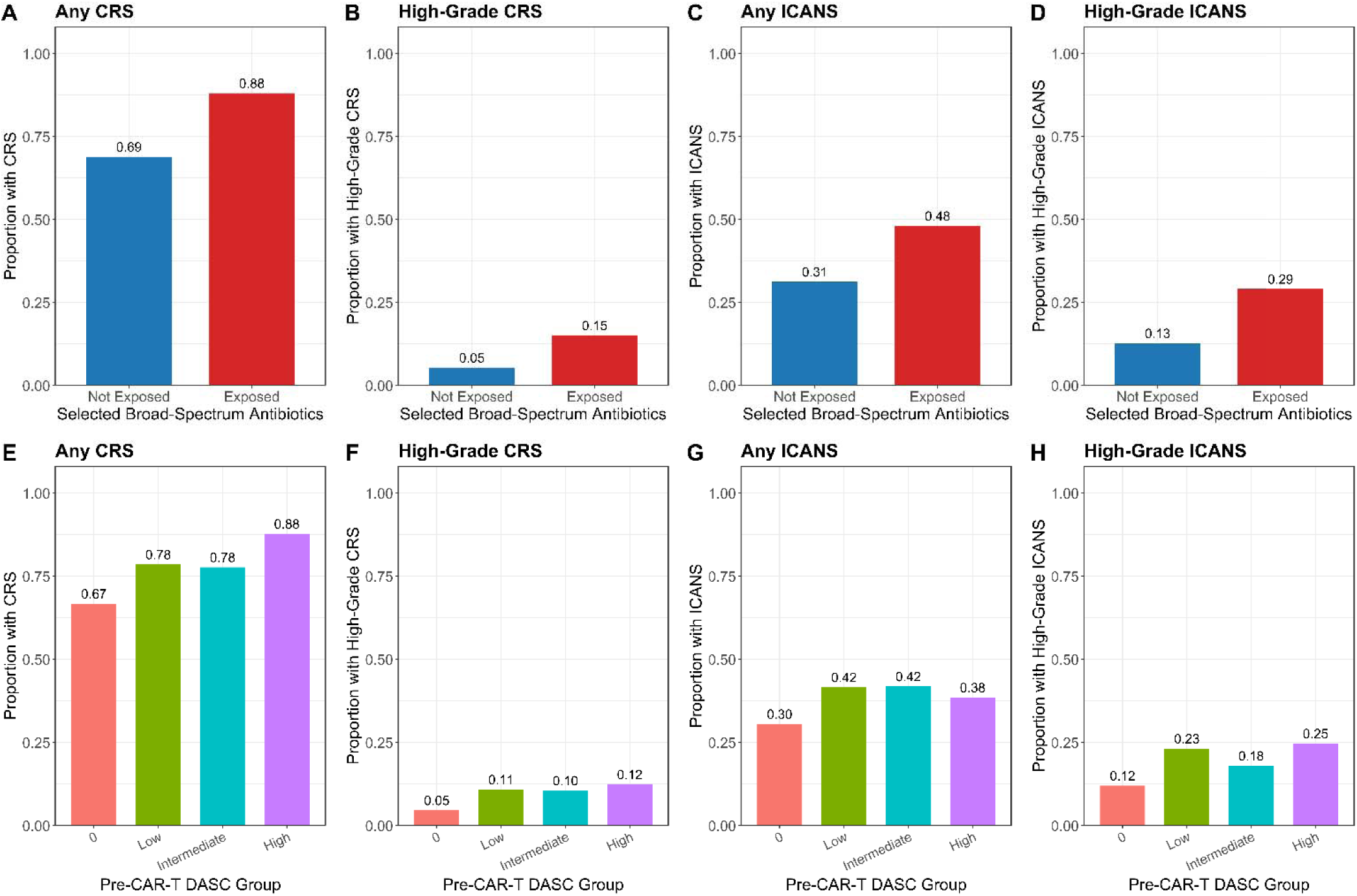
Proportion of patients who developed CRS and ICANS stratified by antibiotic exposure before CAR-T A-H. Bar plots depict the proportion of patients exposed who developed CRS (A, E), CRS grade ≥3 (B, F), ICANS (C, G), and ICANS grade ≥3 (D, H) after CAR-T, based on antibiotic exposure in the 28 days before CAR-T. In panels A-D, red denotes patients exposed to selected broad-spectrum antibiotics and blue denotes those not exposed. In panels E-H, red depicts DASC score of zero, green depicts Low DASC score, blue depicts intermediate DASC score, and purple depicts High DASC score. Patients were stratified into four groups based on DASC score; DASC score = zero, DASC score between 1-46 (low), DASC score between 47-126 (intermediate), and DASC score between 127-544 (high). The DASC score ranges comprising the low, intermediate, and high groups reflect the bottom, middle, and upper tertile ranges among patients with a DASC score > 0.

Sensitivity analyses generally showed associations in the same direction as the core models for OS, progression, CRS, and ICANS. Models incorporating CRP or ferritin showed attenuation of several estimates and loss of statistical significance. These models also included fewer patients and events and used a simplified disease covariate. Intermediate and high DASC groups remained significantly associated with progression, and the intermediate DASC group remained significantly associated with mortality in CRP- and ferritin-adjusted models (**Tables S22–S23; Figures S2–S3**).

### CAR-T cell expansion and persistence kinetics

We next examined associations between selected antibiotic exposure and DASC score before CAR-T and peak CAR-T transgene copies/μg DNA and CD4+ and CD8+ CAR-T cells/µL in patients from investigational protocols who underwent serial post-CAR-T assessments. Protocol-specific details and the number of patients with available data are in **Table S1**. Selected antibiotic exposure was not associated with a significant difference in any of the three CAR-T expansion measures (**Tables S24-S26**). Violin plots of the distributions of peak CAR-T measures, stratified by selected antibiotic exposure before CAR-T and underlying malignancy, are shown in **Figure 6A-C**. When stratified by underlying malignancy, selected antibiotic-exposed patients showed numerically lower peak transgene copies and CD4+ and CD8+ CAR-T cell counts in ALL, CLL, and MM, whereas this pattern was not observed in NHL. None of the three measures for peak CAR-T expansion varied significantly by pre-CAR-T DASC group (**Tables S27-S29**).

**Figure 6.**
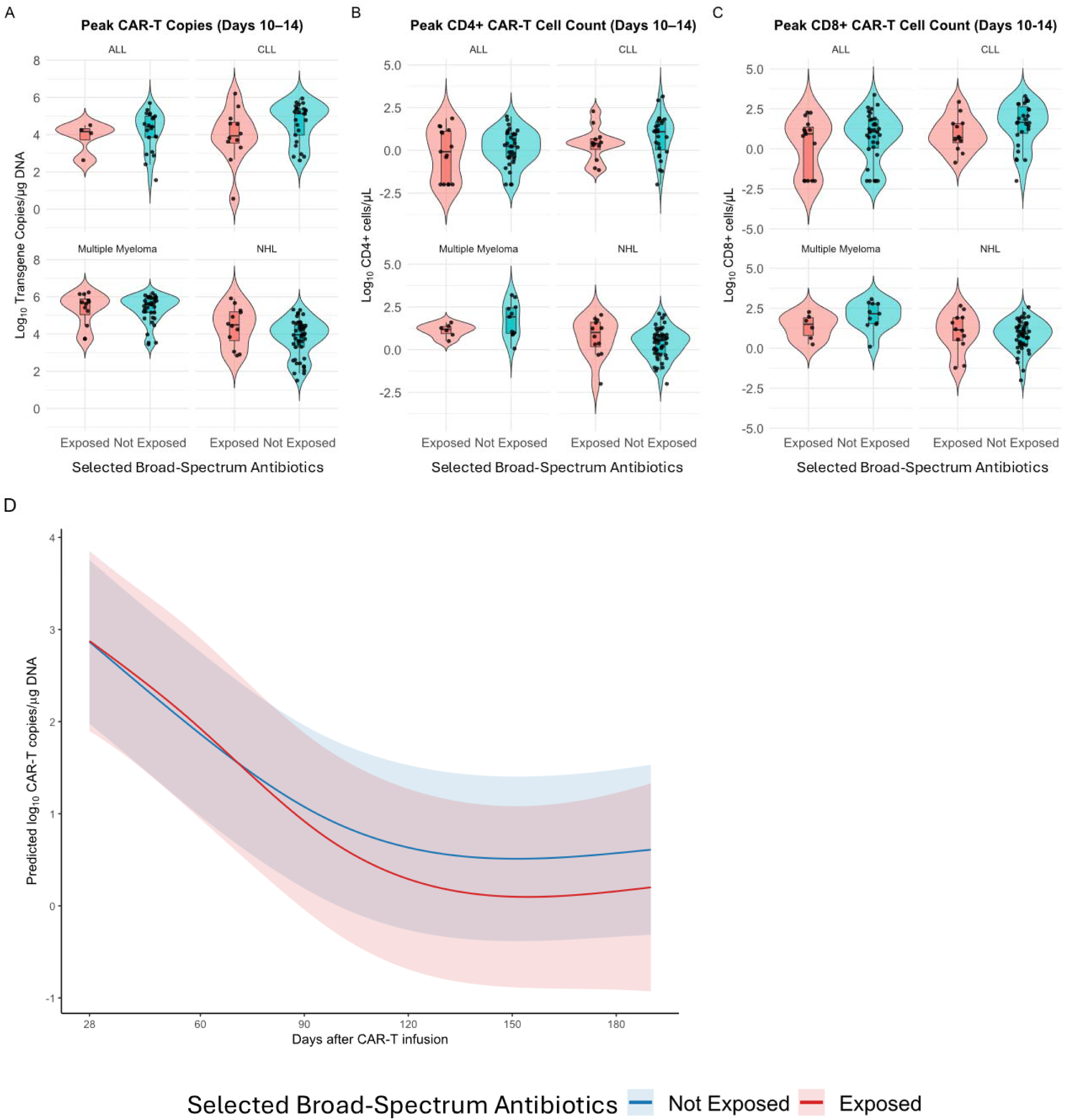
CAR-T cell expansion and persistence kinetics A-D. Points depict individual patients’ peak **(A)** CAR-T transgene copies/μg (n=189), **(B)** CD4+ CAR-T cells/µL (n=205) and (C) CD8+ CAR-T cells/µL (n=205) measured between days 10-14 post-infusion, stratified by selected broad-spectrum antibiotic exposure within 28 days before CAR-T and underlying disease. Violin plots depict the distribution of values, while box plots indicate the median and interquartile range. Values are transformed on a log_10_ scale. In all panels, red denotes patients exposed to selected broad-spectrum antibiotics and blue denotes those not exposed. **D.** Using data from 200 patients, predicted longitudinal CAR-T persistence from days 28–180 (±10) following CAR-T infusion was estimated with a linear mixed-effects model with natural cubic splines for time and a patient-level random intercept. The model was adjusted for age, underlying hematologic malignancy-CAR-T product, ECOG performance status ≥ 2, prior lines of therapy, pre-lymphodepletion LDH, CAR-T cell dose, and steroid exposure. Solid lines represent model-predicted log_10_ CAR-T transgene copies/μg DNA, and shaded regions indicate 95% confidence intervals. There was no significant difference in longitudinal persistence trajectories between patients with and without pre-CAR-T selected broad-spectrum antibiotic exposure (likelihood ratio test for the time-by-exposure interaction: χ² = 3.39, df = 3, p=0.336).

We then evaluated associations between selected antibiotic exposure and DASC score before CAR-T and longitudinal CAR-T persistence (CAR-T transgene copies/µg DNA) between days 28 and 180 (±10) following CAR-T infusion using adjusted linear mixed-effects models with natural cubic splines for time. Longitudinal CAR-T persistence trajectories did not differ according to pre-CAR-T selected antibiotic exposure (likelihood ratio test for the time-by-exposure interaction: χ²=3.39, df=3, p=0.336) (**Figure 6D**). Persistence trajectories did differ significantly according to pre-CAR-T DASC group (likelihood ratio test for the time-by-DASC group interaction: χ²=20.20, df=9, p=0.017), but there was no clear dose-response relationship with DASC: the low DASC group had the greatest decline over time and the high DASC group the least, with the DASC score of zero and intermediate groups showing intermediate patterns (**Figure S4**).

## DISCUSSION

In this retrospective study of 440 patients who received CAR-T, we found that exposure to selected antibiotics in the 28 days preceding CAR-T was associated with increased risk of death, progression, CRS, and ICANS. In addition, we evaluated a novel metric of antibiotic exposure, the DASC score, to capture both the spectrum and duration of all administered antibiotics. These distinct analyses yielded broadly consistent associations between pre-CAR-T antibiotic exposure and increased risk of death, progression, CRS, and ICANS. We also examined pre-CAR-T antibiotic exposure in relation to CAR-T kinetics, finding no clear associations with peak expansion or persistence, although fewer patients had available data. While these findings suggest an association between antibiotic exposure and CAR-T outcomes, residual confounding related to differences in baseline disease characteristics and clinical status remains possible despite adjustment for measured confounders.

The DASC metric provides a more granular assessment of antibiotic exposure than binary classification by incorporating antimicrobial spectrum and cumulative duration to generate a continuous score.^44^ Unlike binary classification, DASC distinguishes brief from prolonged exposure and accounts for cumulative exposure across agents. In our cohort, restricted cubic spline analyses showed a nonlinear exposure–outcome relationship: estimated hazard rose steeply at lower DASC values and appeared to plateau at approximately 60-80. These findings suggest that even a few days of broad-spectrum antibiotic therapy may be sufficient to reach intermediate or high DASC scores, both associated with worse clinical outcomes. This is consistent with clinical and preclinical evidence showing that substantial perturbations of the gut microbiome can occur within days of antibiotic initiation. ^33,45,47^ The apparent plateau remains exploratory, however, and does not establish a clinically actionable threshold.

Pre-CAR-T selected antibiotic exposure was also associated with greater odds of any-grade and high-grade CRS and ICANS, consistent with evidence that microbiome disruption may contribute to immune-mediated toxicities after CAR-T. Our findings extend prior evidence linking antibiotic exposure to ICANS by identifying an association with CRS, which has not been previously described in a large clinical analysis.^32,51,52^

Sensitivity analyses incorporating additional clinical and laboratory covariates generally yielded directionally consistent associations. Adjustment for CRP or ferritin attenuated several estimates, potentially reflecting confounding by baseline inflammation, smaller samples, or differences in sample composition and covariate specification. Nevertheless, the intermediate and high DASC groups remained significantly associated with progression, and the intermediate group with mortality. Residual confounding by disease severity and antibiotic indication cannot be excluded.

A few prior studies have linked antibiotic exposure and altered gut microbiome composition with worsened CAR-T response and increased toxicity.^32,33,36^ Given that CAR-T expansion and persistence are recognized correlates of therapeutic activity across hematologic malignancies, ^38,39^ we examined whether antibiotic exposure was associated with altered CAR-T cell kinetics based on peak expansion and persistence. Neither the binary exposure measure nor DASC group was significantly associated with peak CAR-T expansion. Persistence trajectories did not differ by the binary exposure measure but did differ by DASC group without a clear dose-response pattern. These analyses were restricted to patients with available CAR-T cell count data. Disease-stratified analyses showed numerical trends toward lower peak CAR-T cell counts in antibiotic-exposed patients with ALL, CLL, and MM but not NHL. Prior mechanistic work provides hypotheses for further study: preclinical studies show that microbiome-derived short-chain fatty acids such as butyrate can modulate CD8+ and CAR-T metabolic fitness and effector function,^40^ and antibiotic-induced depletion of microbiome metabolic output has been linked to impaired CAR-T clinical responses.^33^ Antibiotic-associated microbiome perturbation may therefore influence CAR-T efficacy through functional mechanisms not captured by CAR-T cell counts. This hypothesis warrants further investigation, as microbiome composition, metabolomic output, and CAR-T cell function were not assessed in our study.

In exploratory analyses, we also examined antibiotic exposure during the early post-infusion period. Post-CAR-T selected antibiotic exposure was not significantly associated with OS but had an imprecise elevated NRM estimate and a significantly lower progression hazard; the latter association was not reproduced using DASC. Post-infusion antibiotic use was substantially more common than pre-infusion use and often occurs during empiric treatment of fever or CRS. The absence of a corresponding adverse progression association challenges a simple explanation in which antibiotic exposure impairs CAR-T efficacy. It does not exclude a timing-specific effect. These findings should be interpreted with caution given the close relationship between post-CAR-T antibiotic use, infection, and immune toxicities.^43,53-55^ The discordant associations with progression and NRM may reflect confounding by indication and the overlap between antibiotic administration and CAR-T–related inflammatory events, rather than a protective antibiotic effect. Prior studies have also identified infections and severe CAR-T toxicities as important contributors to NRM after CAR-T.^56,57^

Strengths of this study include one of the largest cohorts examining antibiotic exposure and CAR-T outcomes, spanning ALL, CLL, NHL, and MM and multiple CAR-T products. The study combines binary antibiotic classification with quantitative assessment of cumulative spectrum and duration, evaluates both pre- and post-infusion exposure, and directly examines peak CAR-T expansion and long-term persistence. Sensitivity analyses evaluated additional clinical covariates but cannot fully account for differences in disease severity or clinical conditions prompting antibiotics.

This study also has limitations. The retrospective, single-center design precludes causal inference, and residual confounding remains possible despite multivariable adjustment and sensitivity analyses, particularly because the clinical conditions prompting antibiotics may themselves influence outcomes. Variable timing of inflammatory measurements relative to antibiotic treatment also limits their interpretation as confounders or intermediates. The DASC metric is calculated from the number of clinically relevant pathogen categories covered by an agent and does not directly measure effects on intestinal commensals or microbiome function. Analyses of NRM and high-grade CRS and ICANS may have had limited power to detect associations with selected antibiotic exposure and DASC due to limited events that precluded adjusted models. Paired microbiome and metabolomic data were unavailable, preventing direct assessment of the biological effects of antibiotic exposure. CAR-T expansion and persistence were evaluated only in protocol-enrolled subsets, limiting generalizability and statistical power. We did not adjust for multiple comparisons. Few patients receive carbapenems or piperacillin-tazobactam at Fred Hutch. As a result, we included several antibiotics in our pre-specified broad-spectrum classification that have not traditionally been assessed in this setting, but which have potential for microbial dysbiosis and were frequently administered.

In conclusion, pre-CAR-T antibiotic exposure was associated with inferior survival, increased progression, and greater immune toxicity after CAR-T. Although these associations cannot be fully disentangled from the underlying disease and clinical conditions prompting antibiotic use, our findings reinforce the need for timely diagnostic evaluation and individualized reassessment to reduce antimicrobial exposure when clinically appropriate. Given that broad-spectrum antibiotics use is often necessary in this population, studies are needed to evaluate whether restoration of the microbiome, or other strategies to mitigate the impact of antibiotics, can improve outcomes in CAR-T recipients.

## Supplementary Data

Supplementary materials are available online and consist of data provided by the authors to benefit the reader. The posted materials are not copied or edited and are the sole responsibility of the authors, and questions or comments should be addressed to the corresponding author.

### Notes

## Data Availability

De-identified datasets generated and analyzed for this study are available from the corresponding author after publication upon reasonable request, with investigator financial support, and with appropriate documentation of IRB approval and/or data access agreements as applicable. The authors will make best efforts to provide the requested information within three months of the request.

## Acknowledgements

We thank Ryan Basom for database services.

## Author contributions

P.F., F.P., and J.A.H. conceived and designed the study. P.F. and F.P. performed the statistical analyses, with contributions and supervision by J.A.H. P.F., F.P., F.G., and J.A.H. analyzed and interpreted the data. P.F. and F.P. generated the figures. J.M., M.B., K.T., and M.A. collected, curated, and validated the clinical data. J.G., A.J.P., N.E.K., L.F., R.D.C., A.J.C., D.F., A.R., K.M., and E.C.L. provided clinical care, contributed patient-level clinical data, and assisted with interpretation of the findings. J.A.H. supervised the study. P.F. and F.P. prepared the initial draft of the manuscript. All authors critically reviewed and revised the manuscript and approved the final version.

## Patient Consent Statement

All methods were performed in accordance with relevant guidelines and regulations. The study was approved by the Fred Hutchinson Cancer Center Institutional Review Board (FH IRB# 10833) and conducted according to the principles of the Declaration of Helsinki. All participants provided written informed consent prior to protocols and study inclusion.

## Potential conflicts of interest

Joshua A Hill: Consultant for Takeda, CSL Behring, and research funding from Gilead, Takeda, and Merck.

Emily C Liang: Divested stock options from Bristol Myers Squibb.

David Fredricks: Consultant for Seres Therapeutics

Ryan D Cassaday: Research funding from Amgen, Incyte, Kite/Gilead, Pfizer, and Servier; consulting/honoraria from AstraZeneca, Autolus, Cycle Pharma, Kite/Gilead, Merck, Pfizer, Sana Biotechnologies, Servier, and Takeda; and served on a board or advisory committee for Autolus and PeproMene Bio.

Fong Lawrance: Abbvie, Janssen, Merck, Roche Genentech

Kate A Markey: Equity and advisory board for PostBiotics Plus. Prior consulting for Incyte and Crestone.

Noam E Kopmar: Research funding from Kite

Andrew J Portuguese: Consulting for Capvision, ad board for Karyopharm, and research funding from Pfizer, Regeneron, and Johnson & Johnson.

Andrew Cowan: Research Funding from JNJ, BMS, Sanofi, Regeneron, Merck, Caelum, Opna Bio and Karyopharm. Advisory/Consulting for Regeneron, JNJ, BMS, Sanofi, HopeAI, Kite/Arcellx and GSK

All other authors report no conflicts of interest

