## Supplemental Materials for "Cumulative antibiotic burden before CAR T-cell therapy is associated with inferior outcomes and immune toxicity"

**SUPPLEMENTAL RESULTS**

| **Table S1. Investigational protocols contributing participants to the analyses** | | | | | |
| --- | --- | --- | --- | --- | --- |
| **NCT number** | **NCT01865617** | **NCT03103971** | **NCT03338972** | **NCT03502577** | **NCT04359784** |
| **Investigational product** | **JCAR014^1^** | **huJCAR014^2^** | **FCARH143^3^** | **FCARH143 + crenigacestat^4^** | **Anakinra** |
| **Study phase** | Phase 1/2 | Phase 1 | Phase 1 | Phase 1 | Phase 2 |
| **Target (costimulatory domain)** | CD19 (4-1BB) | CD19 (4-1BB) | BCMA (4-1BB) | BCMA (4-1BB) | N/A |
| **Indication** | R/R B-cell ALL, CLL, or NHL | R/R B-cell NHL | R/R multiple myeloma | R/R multiple myeloma | Prevention of CRS/ICANS in patients receiving CD19-directed CAR-T cells for B-cell NHL |
| **Survival analysis, No.** | 176 | 42 | 25 | 17 | 88 |
| **Peak CD4+ CAR-T count analysis, No.** | 167 | — | 23 | 15 | — |
| **Peak CD8+ CAR-T count analysis, No.** | 167 | — | 23 | 15 | — |
| **Peak CAR-T transgene copies analysis, No.** | 150 | — | 24 | 15 | — |
| **CAR-T transgene persistence analysis, No.** | 163 | — | 25 | 12 | — |
| **Persistence observations per patient, median (IQR)** | 3 (2–4) | — | 11 (9–14) | 11.5 (8–14.5) | — |
| **Days from CAR-T infusion to last CAR-T persistence measurement, median (IQR)** | 112 (76.5–172) | — | 167 (134–179) | 165 (123.2–187.5) | — |
| Abbreviations: ALL, acute lymphoblastic leukemia; BCMA, B-cell maturation antigen; CAR-T, chimeric antigen receptor T-cell therapy; CLL, chronic lymphocytic leukemia; CRS, cytokine release syndrome; GSI, γ-secretase inhibitor; ICANS, immune effector cell–associated neurotoxicity syndrome; IQR, interquartile range; NHL, non-Hodgkin lymphoma; R/R, relapsed or refractory; scFv, single-chain variable fragment; tEGFR, truncated epidermal growth factor receptor.  ¹JCAR014 is an investigational CD19-directed CAR-T-cell product containing a 4-1BB costimulatory domain and murine CD19-targeted scFv, administered at a 1:1 ratio of CD4⁺ to CD8⁺ CAR-T cells.  ²huJCAR014 is a modified version of JCAR014 containing a fully human CD19-targeted scFv and is also known as JCAR021.  ³FCARH143 is an investigational BCMA-directed CAR-T-cell product containing a 4-1BB costimulatory domain and tEGFR.  ⁴Crenigacestat is a GSI administered in combination with FCARH143. | | | | | |

| ­­**Table S2. Univariate and multivariate regression results for associations between pre-CAR-T selected broad-spectrum antibiotic exposure and overall survival (131 events)** | | | | |
| --- | --- | --- | --- | --- |
| **Covariate** | **Univariate HR (95% CI)** | **p-value** | **Adjusted HR (95% CI)** | **p-value** |
| **Selected broad-spectrum antibiotic exposure pre-CAR-T** |  |  |  |  |
| Exposed | 2.24 (1.56–3.19) | <0.001 | 1.94 (1.33–2.83) | <0.001 |
| Not Exposed | Reference | — | Reference | — |
| **Age (per 10-year increase)** | 0.90 (0.79–1.01) | 0.082 | 1.11 (0.95–1.29) | 0.203 |
| **Underlying hematologic malignancy / CAR-T product** |  |  |  |  |
| ALL - huJCAR014 | Reference | — | Reference | — |
| ALL - JCAR014 | 1.42 (0.61–3.29) | 0.412 | 1.25 (0.53–2.92) | 0.612 |
| CLL - JCAR014 | 1.22 (0.51–2.89) | 0.659 | 0.72 (0.29–1.81) | 0.487 |
| Multiple Myeloma - Ciltacabtagene  autoleucel (BCMA) | 0.31 (0.11–0.87) | 0.027 | 0.21 (0.07–0.64) | 0.006 |
| Multiple Myeloma - Idecabtagene vicleucel  (BCMA) | 0.43 (0.12–1.45) | 0.172 | 0.27 (0.08–0.96) | 0.043 |
| Multiple Myeloma - tEGFR+ BCMA | 0.51 (0.18–1.40) | 0.189 | 0.21 (0.07–0.65) | 0.007 |
| NHL - huJCAR014 | 0.53 (0.16–1.82) | 0.316 | 0.39 (0.11–1.36) | 0.138 |
| NHL - JCAR014 | 1.39 (0.61–3.16) | 0.43 | 1.10 (0.47–2.55) | 0.826 |
| NHL - Lisocabtagene  maraleucel (CD19) | 1.01 (0.44–2.34) | 0.973 | 0.76 (0.32–1.81) | 0.529 |
| **ECOG performance status** |  |  |  |  |
| ≥ 2 | 2.03 (1.28–3.21) | 0.002 | 2.05 (1.27–3.31) | 0.003 |
| < 2 | Reference | — | Reference | — |
| **Prior lines of therapy (per 1-line increase)** | 1.01 (0.94–1.07) | 0.871 | 1.11 (1.02–1.20) | 0.015 |
| **Pre-lymphodepletion LDH (per 100 U/L)** | 1.14 (1.10–1.18) | <0.001 | 1.12 (1.08–1.16) | <0.001 |
| Abbreviations: CAR-T, chimeric antigen receptor T cell therapy; HR, hazard ratio; CI, confidence interval; ALL, acute lymphoblastic leukemia; CLL, chronic lymphocytic leukemia; NHL, non-Hodgkin’s lymphoma; HCT, hematopoietic cell transplant. | | | | |

| **Table S3. Univariate and multivariate regression results for associations between pre-CAR-T selected broad-spectrum antibiotic exposure and progression (202 events)** | | | | |
| --- | --- | --- | --- | --- |
| **Covariate** | **Univariate HR (95% CI)** | **p-value** | **Adjusted HR (95% CI)** | **p-value** |
| **Selected broad-spectrum antibiotic exposure pre-CAR-T** |  |  |  |  |
| Exposed | 1.62 (1.19–2.20) | 0.002 | 1.48 (1.07–2.03) | 0.017 |
| Not Exposed | Reference | — | Reference | — |
| **Age (per 10-year increase)** | 0.86 (0.78–0.95) | 0.004 | 0.97 (0.86–1.11) | 0.676 |
| **Underlying hematologic malignancy / CAR-T product** |  |  |  |  |
| ALL - huJCAR014 | Reference | — | Reference | — |
| ALL - JCAR014 | 0.69 (0.36–1.32) | 0.267 | 0.65 (0.34–1.24) | 0.188 |
| CLL - JCAR014 | 0.74 (0.38–1.42) | 0.359 | 0.60 (0.30–1.24) | 0.167 |
| Multiple Myeloma - Ciltacabtagene autoleucel (BCMA) | 0.20 (0.09–0.42) | <0.001 | 0.20 (0.09–0.46) | <0.001 |
| Multiple Myeloma - Idecabtagene vicleucel  (BCMA) | 0.36 (0.15–0.85) | 0.021 | 0.32 (0.13–0.81) | 0.016 |
| Multiple Myeloma - tEGFR+ BCMA | 0.38 (0.18–0.79) | 0.009 | 0.32 (0.14–0.75) | 0.008 |
| NHL - huJCAR014 | 0.84 (0.39–1.78) | 0.647 | 0.73 (0.33–1.61) | 0.439 |
| NHL - JCAR014 | 1.34 (0.74–2.41) | 0.336 | 1.25 (0.68–2.31) | 0.477 |
| NHL - Lisocabtagene  maraleucel (CD19) | 0.61 (0.33–1.13) | 0.114 | 0.58 (0.30–1.12) | 0.103 |
| **ECOG performance status** |  |  |  |  |
| ≥ 2 | 1.42 (0.94–2.14) | 0.095 | 1.39 (0.91–2.14) | 0.13 |
| < 2 | Reference | — | Reference | — |
| **Prior lines of therapy (per 1-line increase)** | 0.96 (0.91–1.01) | 0.14 | 1.03 (0.96–1.10) | 0.486 |
| **Pre-lymphodepletion LDH (per 100 U/L)** | 1.13 (1.09–1.17) | <0.001 | 1.11 (1.07–1.16) | <0.001 |
| Abbreviations: CAR-T, chimeric antigen receptor T cell therapy; HR, hazard ratio; CI, confidence interval; ALL, acute lymphoblastic leukemia; CLL, chronic lymphocytic leukemia; NHL, non-Hodgkin’s lymphoma; HCT, hematopoietic cell transplant. | | | | |

| **Table S4. Univariate regression results for associations between pre-CAR-T selected broad-spectrum antibiotic exposure and non-relapse mortality (29 events)** | | |
| --- | --- | --- |
| **Covariate** | **Univariate HR (95% CI)** | **p-value** |
| **Selected broad-spectrum antibiotic exposure pre-CAR-T** |  |  |
| Exposed | 1.56 (0.69-3.52) | 0.287 |
| Not Exposed | Reference | — |
| Abbreviations: CAR-T, chimeric antigen receptor T cell therapy; HR, hazard ratio; CI, confidence interval. | | |

| **Table S5. Univariate and multivariate regression results for associations between pre-CAR-T DASC score and overall survival (131 events)** | | | | |
| --- | --- | --- | --- | --- |
| **Covariate** | **Univariate HR (95% CI)** | **p-value** | **Adjusted HR (95% CI)** | **p-value** |
| **DASC antibiotic exposure** |  |  |  |  |
| Low | 1.90 (1.14–3.16) | 0.013 | 1.47 (0.87–2.50) | 0.152 |
| Intermediate | 3.18 (2.02–4.99) | <0.001 | 2.39 (1.47–3.87) | <0.001 |
| High | 2.91 (1.84–4.58) | <0.001 | 2.24 (1.39–3.59) | <0.001 |
| None | Reference | — | Reference | — |
| **Age (per 10-year increase)** | 0.90 (0.79–1.01) | 0.082 | 1.10 (0.94–1.28) | 0.241 |
| **Underlying hematologic malignancy / CAR-T product** |  |  |  |  |
| ALL - huJCAR014 | Reference | — | Reference | — |
| ALL - JCAR014 | 1.42 (0.61–3.29) | 0.412 | 1.39 (0.60–3.24) | 0.443 |
| CLL - JCAR014 | 1.22 (0.51–2.89) | 0.659 | 0.82 (0.33–2.03) | 0.665 |
| Multiple Myeloma - Ciltacabtagene autoleucel (BCMA) | 0.31 (0.11–0.87) | 0.027 | 0.26 (0.09–0.79) | 0.018 |
| Multiple Myeloma - Idecabtagene vicleucel  (BCMA) | 0.43 (0.12–1.45) | 0.172 | 0.31 (0.09–1.12) | 0.073 |
| Multiple Myeloma - tEGFR+ BCMA | 0.51 (0.18–1.40) | 0.189 | 0.26 (0.08–0.84) | 0.024 |
| NHL - huJCAR014 | 0.53 (0.16–1.82) | 0.316 | 0.53 (0.15–1.84) | 0.316 |
| NHL - JCAR014 | 1.39 (0.61–3.16) | 0.43 | 1.27 (0.55–2.95) | 0.576 |
| NHL - Lisocabtagene  maraleucel (CD19) | 1.01 (0.44–2.34) | 0.973 | 1.01 (0.42–2.42) | 0.98 |
| **ECOG performance status** |  |  |  |  |
| ≥ 2 | 2.03 (1.28–3.21) | 0.002 | 1.96 (1.21–3.18) | 0.006 |
| < 2 | Reference | — | Reference | — |
| **Prior lines of therapy (per 1-line increase)** | 1.01 (0.94–1.07) | 0.871 | 1.12 (1.03–1.21) | 0.01 |
| **Pre-lymphodepletion LDH (per 100 U/L)** | 1.14 (1.10–1.18) | <0.001 | 1.11 (1.07–1.16) | <0.001 |
| Abbreviations: CAR-T, chimeric antigen receptor T cell therapy; DASC, days of antibiotic spectrum coverage; HR, hazard ratio; CI, confidence interval; ALL, acute lymphoblastic leukemia; CLL, chronic lymphocytic leukemia; NHL, non-Hodgkin’s lymphoma; HCT, hematopoietic cell transplant. | | | | |

| **Table S6. Univariate and multivariate regression results for associations between pre-CAR-T DASC score and progression (202 events)** | | | | |
| --- | --- | --- | --- | --- |
| **Covariate** | **Univariate HR (95% CI)** | **p-value** | **Adjusted HR (95% CI)** | **p-value** |
| **DASC antibiotic exposure** |  |  |  |  |
| Low | 1.63 (1.10–2.41) | 0.014 | 1.25 (0.83–1.88) | 0.281 |
| Intermediate | 2.15 (1.47–3.14) | <0.001 | 1.70 (1.14–2.54) | 0.009 |
| High | 2.01 (1.38–2.93) | <0.001 | 1.72 (1.16–2.54) | 0.007 |
| None | Reference | — | Reference | — |
| **Age (per 10-year increase)** | 0.86 (0.78–0.95) | 0.004 | 0.96 (0.85–1.10) | 0.568 |
| **Underlying hematologic malignancy / CAR-T product** |  |  |  |  |
| ALL - huJCAR014 | Reference | — | Reference | — |
| ALL - JCAR014 | 0.69 (0.36–1.32) | 0.267 | 0.61 (0.32–1.18) | 0.143 |
| CLL - JCAR014 | 0.74 (0.38–1.42) | 0.359 | 0.60 (0.30–1.22) | 0.161 |
| Multiple Myeloma - Ciltacabtagene autoleucel (BCMA) | 0.20 (0.09–0.42) | <0.001 | 0.22 (0.10–0.50) | <0.001 |
| Multiple Myeloma - Idecabtagene vicleucel  (BCMA) | 0.36 (0.15–0.85) | 0.021 | 0.34 (0.14–0.85) | 0.02 |
| Multiple Myeloma - tEGFR+ BCMA | 0.38 (0.18–0.79) | 0.009 | 0.36 (0.15–0.84) | 0.019 |
| NHL - huJCAR014 | 0.84 (0.39–1.78) | 0.647 | 0.80 (0.37–1.74) | 0.575 |
| NHL - JCAR014 | 1.34 (0.74–2.41) | 0.336 | 1.31 (0.71–2.42) | 0.386 |
| NHL - Lisocabtagene  maraleucel (CD19) | 0.61 (0.33–1.13) | 0.114 | 0.64 (0.34–1.23) | 0.179 |
| **ECOG performance status** |  |  |  |  |
| ≥ 2 | 1.42 (0.94–2.14) | 0.095 | 1.30 (0.84–2.00) | 0.242 |
| < 2 | Reference | — | Reference | — |
| **Prior lines of therapy (per 1-line increase)** | 0.96 (0.91–1.01) | 0.14 | 1.03 (0.96–1.10) | 0.478 |
| **Pre-lymphodepletion LDH (per 100 U/L)** | 1.13 (1.09–1.17) | <0.001 | 1.11 (1.06–1.15) | <0.001 |
| Abbreviations: CAR-T, chimeric antigen receptor T cell therapy; DASC, days of antibiotic spectrum coverage; HR, hazard ratio; CI, confidence interval; ALL, acute lymphoblastic leukemia; CLL, chronic lymphocytic leukemia; NHL, non-Hodgkin’s lymphoma; HCT, hematopoietic cell transplant. | | | | |

| **Table S7. Univariate regression results for associations between pre-CAR-T DASC score and non-relapse mortality (29 events)** | | |
| --- | --- | --- |
| **Covariate** | **Univariate HR (95% CI)** | **p-value** |
| **DASC antibiotic exposure** |  |  |
| Low | 1.69 (0.53–5.39) | 0.376 |
| Intermediate | 4.12 (1.62–10.50) | 0.003 |
| High | 3.29 (1.25–8.66) | 0.016 |
| None | Reference | — |
| Abbreviations: CAR-T, chimeric antigen receptor T cell therapy; DASC, days of antibiotic spectrum coverage; HR, hazard ratio; CI, confidence interval. | | |

| **Table S8. Univariate and multivariate regression results for associations between pre- and post-CAR-T selected broad-spectrum antibiotic exposure and overall survival (131 events)** | | | | |
| --- | --- | --- | --- | --- |
| **Covariate** | **Univariate HR**  **(95% CI)** | **p-value** | **Adjusted HR**  **(95% CI)** | **p-value** |
| **Selected broad-spectrum antibiotic exposure pre-CAR-T** |  |  |  |  |
| Exposed | 2.22 (1.54–3.21) | <0.001 | 1.87 (1.26–2.78) | 0.002 |
| Not Exposed | Reference | — | Reference | — |
| **Selected broad-spectrum antibiotic exposure post-CAR-T** |  |  |  |  |
| Exposed | 1.47 (0.96–2.24) | 0.074 | 1.27 (0.82–1.99) | 0.288 |
| Not Exposed | Reference | — | Reference | — |
| **Age (per 10-year increase)** | 0.92 (0.81-1.05) | 0.203 | 1.15 (0.98–1.36) | 0.081 |
| **Underlying hematologic malignancy / CAR-T product** |  |  |  |  |
| ALL - huJCAR014 | Reference | — | Reference | — |
| ALL - JCAR014 | 1.52 (0.62–3.73) | 0.361 | 1.41 (0.57–3.51) | 0.46 |
| CLL - JCAR014 | 1.26 (0.50–3.20) | 0.623 | 0.69 (0.26–1.83) | 0.449 |
| Multiple Myeloma - Ciltacabtagene  autoleucel (BCMA) | 0.35 (0.12–1.05) | 0.062 | 0.23 (0.07–0.73) | 0.012 |
| Multiple Myeloma - Idecabtagene  vicleucel (BCMA) | 0.49 (0.14–1.74) | 0.269 | 0.27 (0.07–1.01) | 0.053 |
| Multiple Myeloma - tEGFR+ BCMA | 0.58 (0.20–1.68) | 0.319 | 0.21 (0.06–0.69) | 0.01 |
| NHL - huJCAR014 | 0.62 (0.17–2.19) | 0.455 | 0.43 (0.12–1.60) | 0.208 |
| NHL - JCAR014 | 1.57 (0.65–3.78) | 0.312 | 1.24 (0.50–3.05) | 0.642 |
| NHL - Lisocabtagene  maraleucel (CD19) | 1.14 (0.47–2.78) | 0.775 | 0.82 (0.32–2.09) | 0.678 |
| **ECOG performance status** |  |  |  |  |
| ≥ 2 | 2.06 (1.29–3.30) | 0.003 | 2.08 (1.27–3.41) | 0.004 |
| < 2 | Reference | — | Reference | — |
| **Prior lines of therapy (per 1-line increase)** | 1.02 (0.95–1.08) | 0.625 | 1.12 (1.03–1.22) | 0.007 |
| **Pre-lymphodepletion LDH (per 100 U/L)** | 1.15 (1.11–1.19) | <0.001 | 1.14 (1.10–1.19) | <0.001 |
| Abbreviations: CAR-T, chimeric antigen receptor T cell therapy; HR, hazard ratio; CI, confidence interval; ALL, acute lymphoblastic leukemia; CLL, chronic lymphocytic leukemia; NHL, non-Hodgkin’s lymphoma; HCT, hematopoietic cell transplant. | | | | |

| **Table S9. Univariate and multivariate regression results for associations between pre- and post-CAR-T selected broad-spectrum antibiotic exposure and progression (202 events)** | | | | |
| --- | --- | --- | --- | --- |
| **Covariate** | **Univariate HR**  **(95% CI)** | **p-value** | **Adjusted HR**  **(95% CI)** | **p-value** |
| **Selected broad-spectrum antibiotic exposure pre-CAR-T** |  |  |  |  |
| Exposed | 1.56 (1.15–2.13) | 0.005 | 1.57 (1.13–2.19) | 0.008 |
| Not Exposed | Reference | — | Reference | — |
| **Selected broad-spectrum antibiotic exposure post-CAR-T** |  |  |  |  |
| Exposed | 0.79 (0.59–1.07) | 0.126 | 0.67 (0.49–0.93) | 0.015 |
| Not Exposed | Reference | — | Reference | — |
| **Age (per 10-year increase)** | 0.87 (0.79-0.97) | 0.008 | 0.98 (0.86–1.11) | 0.743 |
| **Underlying hematologic malignancy / CAR-T product** |  |  |  |  |
| ALL - huJCAR014 | Reference | — | Reference | — |
| ALL - JCAR014 | 0.75 (0.39–1.45) | 0.388 | 0.70 (0.36–1.35) | 0.285 |
| CLL - JCAR014 | 0.79 (0.40–1.56) | 0.498 | 0.62 (0.30–1.29) | 0.2 |
| Multiple Myeloma - Ciltacabtagene  autoleucel (BCMA) | 0.21 (0.10–0.46) | <0.001 | 0.20 (0.09–0.47) | <0.001 |
| Multiple Myeloma - Idecabtagene  vicleucel (BCMA) | 0.39 (0.16–0.93) | 0.034 | 0.35 (0.14–0.90) | 0.029 |
| Multiple Myeloma - tEGFR+ BCMA | 0.41 (0.20–0.86) | 0.019 | 0.33 (0.14–0.79) | 0.013 |
| NHL - huJCAR014 | 0.90 (0.42–1.95) | 0.794 | 0.74 (0.33–1.64) | 0.455 |
| NHL - JCAR014 | 1.42 (0.77–2.60) | 0.263 | 1.25 (0.66–2.35) | 0.491 |
| NHL - Lisocabtagene  maraleucel (CD19) | 0.66 (0.35–1.23) | 0.191 | 0.56 (0.29–1.10) | 0.093 |
| **ECOG performance status** |  |  |  |  |
| ≥ 2 | 1.44 (0.95–2.17) | 0.084 | 1.46 (0.95–2.25) | 0.083 |
| < 2 | Reference | — | Reference | — |
| **Prior lines of therapy (per 1-line increase)** | 0.96 (0.91–1.02) | 0.179 | 1.04 (0.97–1.11) | 0.323 |
| **Pre-lymphodepletion LDH (per 100 U/L)** | 1.13 (1.09–1.17) | <0.001 | 1.13 (1.08–1.17) | <0.001 |
| Abbreviations: CAR-T, chimeric antigen receptor T cell therapy; HR, hazard ratio; CI, confidence interval; ALL, acute lymphoblastic leukemia; CLL, chronic lymphocytic leukemia; NHL, non-Hodgkin’s lymphoma; HCT, hematopoietic cell transplant. | | | | |

| **Table S10. Univariate regression results for associations between post-CAR-T selected broad-spectrum antibiotic exposure and non-relapse mortality (29 events)** | | |
| --- | --- | --- |
| **Covariate** | **Univariate HR**  **(95% CI)** | **p-value** |
| **Selected broad-spectrum antibiotic exposure post-CAR-T** |  |  |
| Exposed | 4.13 (0.97–17.55) | 0.055 |
| Not Exposed | Reference | — |
| Abbreviations: CAR-T, chimeric antigen receptor T cell therapy; HR, hazard ratio; CI, confidence interval. | | |

| **Table S11. Univariate and multivariate regression results for associations between post-CAR-T DASC and overall survival (131 events)** | | | | |
| --- | --- | --- | --- | --- |
| **Covariate** | **Univariate HR**  **(95% CI)** | **p-value** | **Adjusted HR**  **(95% CI)** | **p-value** |
| **Pre-CAR-T DASC** |  |  |  |  |
| Low | 2.04 (1.22–3.40) | 0.007 | 1.55 (0.89–2.70) | 0.12 |
| Intermediate | 3.13 (1.95–5.01) | <0.001 | 2.35 (1.40–3.95) | 0.001 |
| High | 3.04 (1.91–4.85) | <0.001 | 2.30 (1.36–3.89) | 0.002 |
| None | Reference | — | Reference | — |
| **Post-CAR-T DASC** |  |  |  |  |
| Low | 0.44 (0.16–1.24) | 0.121 | 0.35 (0.12–1.01) | 0.051 |
| Intermediate | 0.98 (0.48–2.02) | 0.958 | 0.60 (0.28–1.28) | 0.187 |
| High | 1.60 (0.80–3.20) | 0.185 | 0.61 (0.28–1.33) | 0.217 |
| None | Reference | — | Reference | — |
| **Age (per 10-year increase)** | 0.92 (0.81–1.05) | 0.203 | 1.14 (0.97–1.34) | 0.122 |
| **Underlying hematologic malignancy / CAR-T product** |  |  |  |  |
| ALL - huJCAR014 | Reference | — | Reference | — |
| ALL - JCAR014 | 1.52 (0.62–3.73) | 0.361 | 1.65 (0.67–4.11) | 0.278 |
| CLL - JCAR014 | 1.26 (0.50–3.20) | 0.623 | 0.77 (0.29–2.04) | 0.598 |
| Multiple Myeloma - Ciltacabtagene autoleucel (BCMA) | 0.35 (0.12–1.05) | 0.062 | 0.29 (0.09–0.94) | 0.039 |
| Multiple Myeloma - Idecabtagene vicleucel (BCMA) | 0.49 (0.14–1.74) | 0.269 | 0.36 (0.10–1.34) | 0.126 |
| Multiple Myeloma - tEGFR+ BCMA | 0.58 (0.20–1.68) | 0.319 | 0.26 (0.08–0.86) | 0.028 |
| NHL - huJCAR014 | 0.62 (0.17–2.19) | 0.455 | 0.56 (0.15–2.05) | 0.381 |
| NHL - JCAR014 | 1.57 (0.65–3.78) | 0.312 | 1.39 (0.57–3.42) | 0.468 |
| NHL - Lisocabtagene  maraleucel (CD19) | 1.14 (0.47–2.78) | 0.775 | 1.08 (0.42–2.74) | 0.878 |
| **ECOG performance status** |  |  |  |  |
| ≥ 2 | 2.06 (1.29–3.30) | 0.003 | 2.15 (1.29–3.57) | 0.003 |
| < 2 | Reference | — | Reference | — |
| **Prior lines of therapy (per 1-line increase)** | 1.02 (0.95–1.08) | 0.625 | 1.14 (1.05–1.24) | 0.003 |
| **Pre-lymphodepletion LDH (per 100 U/L)** | 1.15 (1.11–1.19) | <0.001 | 1.13 (1.09–1.18) | <0.001 |
| Abbreviations: CAR-T, chimeric antigen receptor T cell therapy; DASC, days of antibiotic spectrum coverage; HR, hazard ratio; CI, confidence interval; ALL, acute lymphoblastic leukemia; CLL, chronic lymphocytic leukemia; NHL, non-Hodgkin’s lymphoma; HCT, hematopoietic cell transplant. | | | | |

| **Table S12. Univariate and multivariate regression results for associations between post-CAR-T DASC and progression (202 events)** | | | | |
| --- | --- | --- | --- | --- |
| **Covariate** | **Univariate HR**  **(95% CI)** | **p-value** | **Adjusted HR**  **(95% CI)** | **p-value** |
| **Pre-CAR-T DASC** |  |  |  |  |
| Low | 1.63 (1.10–2.41) | 0.014 | 1.27 (0.84–1.92) | 0.267 |
| Intermediate | 2.10 (1.43–3.08) | <0.001 | 1.71 (1.13–2.60) | 0.012 |
| High | 1.97 (1.35–2.87) | <0.001 | 1.76 (1.15–2.68) | 0.009 |
| None | Reference | — | Reference | — |
| **Post-CAR-T DASC** |  |  |  |  |
| Low | 0.54 (0.25–1.15) | 0.109 | 0.59 (0.27–1.27) | 0.176 |
| Intermediate | 1.17 (0.66–2.08) | 0.583 | 0.96 (0.53–1.74) | 0.898 |
| High | 1.45 (0.83–2.53) | 0.194 | 0.73 (0.40–1.34) | 0.309 |
| None | Reference | — | Reference | — |
| **Age (per 10-year increase)** | 0.87 (0.79–0.97) | 0.008 | 0.97 (0.86–1.11) | 0.69 |
| **Underlying hematologic malignancy / CAR-T product** |  |  |  |  |
| ALL - huJCAR014 | Reference | — | Reference | — |
| ALL - JCAR014 | 0.75 (0.39–1.45) | 0.388 | 0.68 (0.35–1.33) | 0.259 |
| CLL - JCAR014 | 0.79 (0.40–1.56) | 0.498 | 0.63 (0.30–1.30) | 0.207 |
| Multiple Myeloma - Ciltacabtagene autoleucel (BCMA) | 0.21 (0.10–0.46) | <0.001 | 0.22 (0.09–0.52) | <0.001 |
| Multiple Myeloma - Idecabtagene vicleucel (BCMA) | 0.39 (0.16–0.93) | 0.034 | 0.33 (0.13–0.84) | 0.02 |
| Multiple Myeloma - tEGFR+ BCMA | 0.41 (0.20–0.86) | 0.019 | 0.33 (0.14–0.80) | 0.014 |
| NHL - huJCAR014 | 0.90 (0.42–1.95) | 0.794 | 0.83 (0.38–1.83) | 0.638 |
| NHL - JCAR014 | 1.42 (0.77–2.60) | 0.263 | 1.35 (0.72–2.54) | 0.347 |
| NHL - Lisocabtagene  maraleucel (CD19) | 0.66 (0.35–1.23) | 0.191 | 0.66 (0.34–1.29) | 0.226 |
| **ECOG performance status** |  |  |  |  |
| ≥ 2 | 1.44 (0.95–2.17) | 0.084 | 1.36 (0.87–2.11) | 0.175 |
| < 2 | Reference | — | Reference | — |
| **Prior lines of therapy (per 1-line increase)** | 0.96 (0.91–1.02) | 0.179 | 1.04 (0.96–1.11) | 0.342 |
| **Pre-lymphodepletion LDH (per 100 U/L)** | 1.13 (1.09–1.17) | <0.001 | 1.11 (1.07–1.16) | <0.001 |
| Abbreviations: CAR-T, chimeric antigen receptor T cell therapy; DASC, days of antibiotic spectrum coverage; HR, hazard ratio; CI, confidence interval; ALL, acute lymphoblastic leukemia; CLL, chronic lymphocytic leukemia; NHL, non-Hodgkin’s lymphoma; HCT, hematopoietic cell transplant. | | | | |

| **Table S13. Univariate regression results for associations between post-CAR-T DASC score and non-relapse mortality (29 events)** | | |
| --- | --- | --- |
| **Covariate** | **Univariate HR^1^ (95% CI)** | **p-value** |
| **DASC antibiotic exposure** |  |  |
| Low | 12,999,988 (0–Inf) | 0.996 |
| Intermediate | 27,106,684 (0–Inf) | 0.996 |
| High | 35,944,613 (0–Inf) | 0.996 |
| None | Reference | — |
| Abbreviations: CAR-T, chimeric antigen receptor T cell therapy; DASC, days of antibiotic spectrum coverage; HR, hazard ratio; CI, confidence interval.  ^1^HRs are not meaningfully estimable due to zero NRM events in the reference group (DASC=0); reported for completeness. | | |

| **Table S14. Univariate and multivariate regression results for associations between pre-CAR-T selected broad-spectrum antibiotic exposure and cytokine release syndrome (322 events)** | | | | |
| --- | --- | --- | --- | --- |
| **Covariate** | **Univariate OR (95% CI)** | **p-value** | **Adjusted OR (95% CI)** | **p-value** |
| **Selected broad-spectrum antibiotic exposure pre-CAR-T** |  |  |  |  |
| Exposed | 3.32 (1.80–6.63) | <0.001 | 3.05 (1.59–6.29) | 0.001 |
| Not Exposed | Reference | — | Reference | — |
| **Age (per 10-year increase)** | 1.01 (0.86–1.19) | 0.881 | 1.06 (0.86–1.30) | 0.606 |
| **Underlying hematologic malignancy / CAR-T product** |  |  |  |  |
| ALL - huJCAR014 | Reference | — | Reference | — |
| ALL - JCAR014 | 0.75 (0.19–2.47) | 0.652 | 0.65 (0.16–2.17) | 0.5 |
| CLL - JCAR014 | 1.11 (0.27–3.96) | 0.875 | 0.82 (0.19–3.13) | 0.777 |
| Multiple Myeloma - Ciltacabtagene autoleucel (BCMA) | 0.68 (0.18–2.16) | 0.537 | 0.56 (0.13–1.95) | 0.383 |
| Multiple Myeloma - Idecabtagene vicleucel (BCMA) | 6.00 (0.80–123.00) | 0.124 | 4.64 (0.58–98.23) | 0.198 |
| Multiple Myeloma - tEGFR+ BCMA | 1.85 (0.41–7.91) | 0.402 | 1.17 (0.22–6.01) | 0.845 |
| NHL - huJCAR014 | 0.85 (0.18–3.77) | 0.83 | 0.66 (0.13–3.07) | 0.593 |
| NHL - JCAR014 | 0.30 (0.08–0.93) | 0.05 | 0.25 (0.06–0.79) | 0.026 |
| NHL - Lisocabtagene  maraleucel (CD19) | 0.48 (0.13–1.46) | 0.228 | 0.38 (0.10–1.25) | 0.132 |
| **ECOG performance status** |  |  |  |  |
| ≥ 2 | 1.89 (0.90–4.49) | 0.114 | 1.54 (0.69–3.81) | 0.317 |
| < 2 | Reference | — | Reference | — |
| **Prior lines of therapy (per 1-line increase)** | 1.13 (1.04–1.25) | 0.007 | 1.03 (0.92–1.17) | 0.578 |
| **Pre-lymphodepletion LDH (per 100 U/L)** | 1.04 (0.96–1.16) | 0.412 | 1.03 (0.94–1.17) | 0.604 |
| Abbreviations: CAR-T, chimeric antigen receptor T cell therapy; OR, odds ratio; CI, confidence interval; ALL, acute lymphoblastic leukemia; CLL, chronic lymphocytic leukemia; NHL, non-Hodgkin’s lymphoma; HCT, hematopoietic cell transplant. | | | | |

| **Table S15. Univariate regression results for associations between pre-CAR-T selected broad-spectrum antibiotic exposure and cytokine release syndrome** **grade ≥3 (33 events)** | | |
| --- | --- | --- |
| **Covariate** | **Univariate OR (95% CI)** | **p-value** |
| **Selected broad-spectrum antibiotic exposure pre-CAR-T** |  |  |
| Exposed | 3.16 (1.51–6.52) | 0.002 |
| Not Exposed | Reference | — |
| Abbreviations: CAR-T, chimeric antigen receptor T cell therapy; OR, odds ratio; CI, confidence interval; ALL, acute lymphoblastic leukemia; CLL, chronic lymphocytic leukemia; NHL, non-Hodgkin’s lymphoma; HCT, hematopoietic cell transplant.  ^1^Given the limited number of high-grade CRS events (n=33), pre-CAR-T selected broad-spectrum antibiotic exposure was the only variable included in the model to avoid overfitting. | | |

| **Table S16. Univariate and multivariate regression results for associations between pre-CAR-T selected broad-spectrum antibiotic exposure and immune effector cell-associated neurotoxicity syndrome (154 events)** | | | | |
| --- | --- | --- | --- | --- |
| **Covariate** | **Univariate OR (95% CI)** | **p-value** | **Adjusted OR (95% CI)** | **p-value** |
| **Selected broad-spectrum antibiotic exposure pre-CAR-T** |  |  |  |  |
| Exposed | 2.04 (1.29–3.21) | 0.002 | 1.89 (1.14–3.12) | 0.013 |
| Not Exposed | Reference | — | Reference | — |
| **Age (per 10-year increase)** | 1.00 (0.87–1.17) | 0.958 | 1.24 (1.03–1.52) | 0.027 |
| **Underlying hematologic malignancy / CAR-T product** |  |  |  |  |
| ALL - huJCAR014 | Reference | — | Reference | — |
| ALL - JCAR014 | 1.86 (0.66–5.59) | 0.251 | 1.87 (0.64–5.82) | 0.26 |
| CLL - JCAR014 | 0.90 (0.31–2.80) | 0.851 | 0.62 (0.19–2.07) | 0.427 |
| Multiple Myeloma - Ciltacabtagene autoleucel (BCMA) | 0.41 (0.13–1.27) | 0.111 | 0.33 (0.10–1.14) | 0.075 |
| Multiple Myeloma - Idecabtagene vicleucel (BCMA) | 1.24 (0.37–4.30) | 0.731 | 0.95 (0.25–3.62) | 0.935 |
| Multiple Myeloma - tEGFR+ BCMA | 0.74 (0.24–2.39) | 0.608 | 0.57 (0.15–2.17) | 0.404 |
| NHL - huJCAR014 | 2.68 (0.79–9.80) | 0.122 | 1.68 (0.46–6.50) | 0.442 |
| NHL - JCAR014 | 1.01 (0.36–2.99) | 0.986 | 0.79 (0.27–2.42) | 0.668 |
| NHL - Lisocabtagene  maraleucel (CD19) | 1.01 (0.37–2.93) | 0.985 | 0.60 (0.20–1.87) | 0.362 |
| **ECOG performance status** |  |  |  |  |
| ≥ 2 | 1.74 (0.94–3.20) | 0.075 | 1.53 (0.78–3.00) | 0.214 |
| < 2 | Reference | — | Reference | — |
| **Prior lines of therapy (per 1-line increase)** | 0.94 (0.87–1.01) | 0.103 | 0.97 (0.88–1.08) | 0.592 |
| **Pre-lymphodepletion LDH (per 100 U/L)** | 1.21 (1.10–1.37) | <0.001 | 1.17 (1.06–1.33) | 0.005 |
| Abbreviations: CAR-T, chimeric antigen receptor T cell therapy; OR, odds ratio; CI, confidence interval; ALL, acute lymphoblastic leukemia; CLL, chronic lymphocytic leukemia; NHL, non-Hodgkin’s lymphoma; HCT, hematopoietic cell transplant. | | | | |

| **Table S17. Univariate and multivariate regression results for associations between pre-CAR-T selected broad-spectrum antibiotic exposure and immune effector cell-associated neurotoxicity syndrome grade ≥3 (72 events)** | | | | |
| --- | --- | --- | --- | --- |
| **Covariate** | **Univariate OR (95% CI)** | **p-value** | **Adjusted OR (95% CI)** | **p-value** |
| **Selected broad-spectrum antibiotic exposure pre-CAR-T** |  |  |  |  |
| Exposed | 2.82 (1.64–4.82) | <0.001 | 2.61 (1.47–4.60) | <0.001 |
| Not Exposed | Reference | — | Reference | — |
| **Age (per 10-year increase)** | 0.89 (0.74–1.08) | 0.23 | 0.93 (0.77–1.14) | 0.495 |
| **Underlying hematologic malignancy / CAR-T product** ^1^ |  |  |  |  |
| ALL - huJCAR014 | Reference | — | — | — |
| ALL - JCAR014 | 1.10 (0.35–3.84) | 0.876 | — | — |
| CLL - JCAR014 | 1.08 (0.34–3.86) | 0.896 | — | — |
| Multiple Myeloma - Ciltacabtagene autoleucel (BCMA) | 0.14 (0.03–0.64) | 0.012 | — | — |
| Multiple Myeloma - Idecabtagene vicleucel (BCMA) | 0.26 (0.03–1.38) | 0.135 | — | — |
| Multiple Myeloma - tEGFR+ BCMA | 0.15 (0.02–0.78) | 0.033 | — | — |
| NHL - huJCAR014 | 2.50 (0.69–9.94) | 0.172 | — | — |
| NHL - JCAR014 | 0.38 (0.11–1.41) | 0.131 | — | — |
| NHL - Lisocabtagene  maraleucel (CD19) | 0.57 (0.18–1.97) | 0.339 | — | — |
| **ECOG performance status** |  |  |  |  |
| ≥ 2 | 1.90 (0.90–3.78) | 0.076 | 1.62 (0.75–3.32) | 0.203 |
| < 2 | Reference | — | Reference | — |
| **Prior lines of therapy (per 1-line increase)** | 0.96 (0.87–1.06) | 0.468 | 0.95 (0.85–1.04) | 0.285 |
| **Pre-lymphodepletion LDH (per 100 U/L)** | 1.07 (0.99–1.15) | 0.081 | 1.04 (0.96–1.12) | 0.359 |
| Abbreviations: CAR-T, chimeric antigen receptor T cell therapy; OR, odds ratio; CI, confidence interval; ALL, acute lymphoblastic leukemia; CLL, chronic lymphocytic leukemia; NHL, non-Hodgkin’s lymphoma; HCT, hematopoietic cell transplant.  ^1^Underlying hematologic malignancy-product was excluded from the multivariable model due to limited number of events (n=72) relative to the number of category levels (n=9), to avoid model overfitting. | | | | |

| **Table S18. Univariate and multivariate regression results for associations between pre-CAR-T DASC score and cytokine release syndrome (322 events)** | | | | |
| --- | --- | --- | --- | --- |
| **Covariate** | **Univariate OR (95% CI)** | **p-value** | **Adjusted OR (95% CI)** | **p-value** |
| **Pre-CAR-T DASC score** |  |  |  |  |
| Low | 1.82 (0.97–3.60) | 0.07 | 1.88 (0.96–3.85) | 0.073 |
| Intermediate | 1.73 (0.94–3.36) | 0.089 | 1.66 (0.85–3.40) | 0.152 |
| High | 3.56 (1.71–8.40) | 0.002 | 3.39 (1.56–8.26) | 0.004 |
| None | Reference | — | Reference | — |
| **Age (per 10-year increase)** | 1.01 (0.86–1.19) | 0.881 | 1.04 (0.85–1.28) | 0.706 |
| **Underlying hematologic malignancy / CAR-T product** |  |  |  |  |
| ALL - huJCAR014 | Reference | — | Reference | — |
| ALL - JCAR014 | 0.75 (0.19–2.47) | 0.652 | 0.72 (0.18–2.47) | 0.622 |
| CLL - JCAR014 | 1.11 (0.27–3.96) | 0.875 | 0.96 (0.22–3.72) | 0.95 |
| Multiple Myeloma - Ciltacabtagene  autoleucel (BCMA) | 0.68 (0.18–2.16) | 0.537 | 0.71 (0.17–2.55) | 0.617 |
| Multiple Myeloma - Idecabtagene vicleucel  (BCMA) | 6.00 (0.80–123.00) | 0.124 | 5.68 (0.70–121.19) | 0.147 |
| Multiple Myeloma - tEGFR+ BCMA | 1.85 (0.41–7.91) | 0.402 | 1.56 (0.29–8.05) | 0.596 |
| NHL - huJCAR014 | 0.85 (0.18–3.77) | 0.83 | 0.85 (0.17–3.99) | 0.835 |
| NHL - JCAR014 | 0.30 (0.08–0.93) | 0.05 | 0.29 (0.07–0.93) | 0.05 |
| NHL - Lisocabtagene  maraleucel (CD19) | 0.48 (0.13–1.46) | 0.228 | 0.50 (0.13–1.65) | 0.281 |
| **ECOG performance status** |  |  |  |  |
| ≥ 2 | 1.89 (0.90–4.49) | 0.114 | 1.54 (0.69–3.79) | 0.317 |
| < 2 | Reference | — | Reference | — |
| **Prior lines of therapy (per 1-line increase)** | 1.13 (1.04–1.25) | 0.007 | 1.04 (0.92–1.18) | 0.524 |
| **Pre-lymphodepletion LDH (per 100 U/L)** | 1.04 (0.96–1.16) | 0.412 | 1.03 (0.94–1.16) | 0.582 |
| Abbreviations: CAR-T, chimeric antigen receptor T cell therapy; DASC, days of antibiotic spectrum coverage; OR, odds ratio; CI, confidence interval; ALL, acute lymphoblastic leukemia; CLL, chronic lymphocytic leukemia; NHL, non-Hodgkin’s lymphoma; HCT, hematopoietic cell transplant. | | | | |

| **Table S19. Univariate regression results for associations between pre-CAR-T DASC score and cytokine release syndrome** **grade ≥3 (33 events)** | | |
| --- | --- | --- |
| **Covariate** | **Univariate OR (95% CI)** | **p-value** |
| **Pre-CAR-T DASC score** |  |  |
| Low | 2.55 (0.90–6.75) | 0.064 |
| Intermediate | 2.46 (0.87–6.52) | 0.074 |
| High | 2.96 (1.10–7.66) | 0.026 |
| None | Reference | — |
| Abbreviations: CAR-T, chimeric antigen receptor T cell therapy; DASC, days of antibiotic spectrum coverage; OR, odds ratio; CI, confidence interval; ALL, acute lymphoblastic leukemia; CLL, chronic lymphocytic leukemia; NHL, non-Hodgkin’s lymphoma; HCT, hematopoietic cell transplant.  ^1^Given the limited number of high-grade CRS events (n=33), pre-CAR-T DASC score was the only variable included in the model to avoid overfitting. | | |

| **Table S20. Univariate and multivariate regression results for associations between pre-CAR-T DASC score and immune effector cell-associated neurotoxicity syndrome (154 events)** | | | | |
| --- | --- | --- | --- | --- |
| **Covariate** | **Univariate OR (95% CI)** | **p-value** | **Adjusted OR (95% CI)** | **p-value** |
| **Pre-CAR-T DASC score** |  |  |  |  |
| Low | 1.62 (0.92–2.85) | 0.092 | 1.47 (0.80–2.69) | 0.212 |
| Intermediate | 1.64 (0.93–2.86) | 0.082 | 1.16 (0.62–2.15) | 0.629 |
| High | 1.43 (0.80–2.51) | 0.221 | 1.13 (0.60–2.09) | 0.696 |
| None | Reference | — | Reference | — |
| **Age (per 10-year increase)** | 1.00 (0.87–1.17) | 0.958 | 1.21 (1.001–1.47) | 0.051 |
| **Underlying hematologic malignancy / CAR-T product** |  |  |  |  |
| ALL - huJCAR014 | Reference | — | Reference | — |
| ALL - JCAR014 | 1.86 (0.66–5.59) | 0.251 | 2.05 (0.70–6.38) | 0.197 |
| CLL - JCAR014 | 0.90 (0.31–2.80) | 0.851 | 0.72 (0.23–2.38) | 0.581 |
| Multiple Myeloma - Ciltacabtagene  autoleucel (BCMA) | 0.41 (0.13–1.27) | 0.111 | 0.37 (0.11–1.28) | 0.11 |
| Multiple Myeloma - Idecabtagene vicleucel  (BCMA) | 1.24 (0.37–4.30) | 0.731 | 1.06 (0.29–4.06) | 0.926 |
| Multiple Myeloma - tEGFR+ BCMA | 0.74 (0.24–2.39) | 0.608 | 0.61 (0.16–2.35) | 0.47 |
| NHL - huJCAR014 | 2.68 (0.79–9.80) | 0.122 | 1.92 (0.53–7.39) | 0.329 |
| NHL - JCAR014 | 1.01 (0.36–2.99) | 0.986 | 0.84 (0.29–2.57) | 0.747 |
| NHL - Lisocabtagene  maraleucel (CD19) | 1.01 (0.37–2.93) | 0.985 | 0.69 (0.24–2.15) | 0.51 |
| **ECOG performance status** |  |  |  |  |
| ≥ 2 | 1.74 (0.94–3.20) | 0.075 | 1.68 (0.86–3.28) | 0.126 |
| < 2 | Reference | — | Reference | — |
| **Prior lines of therapy (per 1-line increase)** | 0.94 (0.87–1.01) | 0.103 | 0.99 (0.89–1.09) | 0.78 |
| **Pre-lymphodepletion LDH (per 100 U/L)** | 1.21 (1.10–1.37) | <0.001 | 1.18 (1.07–1.34) | 0.005 |
| Abbreviations: CAR-T, chimeric antigen receptor T cell therapy; DASC, days of antibiotic spectrum coverage; OR, odds ratio; CI, confidence interval; ALL, acute lymphoblastic leukemia; CLL, chronic lymphocytic leukemia; NHL, non-Hodgkin’s lymphoma; HCT, hematopoietic cell transplant. | | | | |

| **Table S21. Univariate and multivariate regression results for associations between pre-CAR-T DASC score and immune effector cell-associated neurotoxicity syndrome grade ≥3 (72 events)** | | | | |
| --- | --- | --- | --- | --- |
| **Covariate** | **Univariate OR (95% CI)** | **p-value** | **Adjusted OR (95% CI)** | **p-value** |
| **Pre-CAR-T DASC score** |  |  |  |  |
| Low | 2.21 (1.08–4.39) | 0.025 | 2.09 (1.01–4.20) | 0.04 |
| Intermediate | 1.61 (0.75–3.29) | 0.204 | 1.34 (0.60–2.82) | 0.461 |
| High | 2.41 (1.20–4.74) | 0.012 | 2.16 (1.05–4.34) | 0.033 |
| None | Reference | — | Reference | — |
| **Age (per 10-year increase)** | 0.89 (0.74–1.08) | 0.23 | 0.93 (0.77–1.13) | 0.461 |
| **Underlying hematologic malignancy / CAR-T product** ^1^ |  |  |  |  |
| ALL - huJCAR014 | Reference | — | — | — |
| ALL - JCAR014 | 1.10 (0.35–3.84) | 0.876 | — | — |
| CLL - JCAR014 | 1.08 (0.34–3.86) | 0.896 | — | — |
| Multiple Myeloma - Ciltacabtagene  autoleucel (BCMA) | 0.14 (0.03–0.64) | 0.012 | — | — |
| Multiple Myeloma - Idecabtagene vicleucel  (BCMA) | 0.26 (0.03–1.38) | 0.135 | — | — |
| Multiple Myeloma - tEGFR+ BCMA | 0.15 (0.02–0.78) | 0.033 | — | — |
| NHL - huJCAR014 | 2.50 (0.69–9.94) | 0.172 | — | — |
| NHL - JCAR014 | 0.38 (0.11–1.41) | 0.131 | — | — |
| NHL - Lisocabtagene  maraleucel (CD19) | 0.57 (0.18–1.97) | 0.339 | — | — |
| **ECOG performance status** |  |  |  |  |
| ≥ 2 | 1.90 (0.90–3.78) | 0.076 | 1.78 (0.83–3.62) | 0.121 |
| < 2 | Reference | — | Reference | — |
| **Prior lines of therapy (per 1-line increase)** | 0.96 (0.87–1.06) | 0.468 | 0.96 (0.86–1.05) | 0.376 |
| **Pre-lymphodepletion LDH (per 100 U/L)** | 1.07 (0.99–1.15) | 0.081 | 1.05 (0.97–1.14) | 0.205 |
| Abbreviations: CAR-T, chimeric antigen receptor T cell therapy; DASC, days of antibiotic spectrum coverage; OR, odds ratio; CI, confidence interval; ALL, acute lymphoblastic leukemia; CLL, chronic lymphocytic leukemia; NHL, non-Hodgkin’s lymphoma; HCT, hematopoietic cell transplant.  ^1^Underlying hematologic malignancy-product was excluded from the multivariable model due to limited number of events (n=72) relative to the number of category levels (n=9), to avoid model overfitting. | | | | |

| **Table S22. Sensitivity analyses of associations between pre-CAR-T selected broad-spectrum antibiotic exposure and clinical outcomes** | | | | | |
| --- | --- | --- | --- | --- | --- |
| **Outcome** | **Model** | **Adjusted HR/OR (95% CI)^1^** | **p-value** | **Number of patients^2^** | **Number of events^2^** |
| **Overall survival** | **Core^3^** | 1.94 (1.33–2.83) | <0.001 | 440 | 131 |
|  | **Core + BSI** | 1.91 (1.30–2.79) | <0.001 | 440 | 131 |
|  | **Core + any neutropenia** | 1.71 (1.14–2.57) | 0.01 | 440 | 131 |
|  | **Core + infusion time period^4^** | 1.95 (1.33–2.86) | <0.001 | 440 | 131 |
|  | **Core + high-risk disease^5^** | 1.80 (1.23–2.64) | 0.002 | 440 | 131 |
|  | **Core + bridging therapy** | 1.92 (1.32–2.80) | <0.001 | 440 | 131 |
|  | **Core + prior auto** | 1.94 (1.33–2.82) | <0.001 | 440 | 131 |
|  | **Core + prior allo** | 1.94 (1.33–2.84) | <0.001 | 440 | 131 |
|  | **Core + sex** | 1.88 (1.28–2.75) | 0.001 | 440 | 131 |
|  | **Reduced Core (CRP)^6^** | 1.54 (0.96-2.48) | 0.071 | 309 | 89 |
|  | **Reduced Core + CRP^6^** | 1.38 (0.84–2.27) | 0.209 | 309 | 89 |
|  | **Reduced Core (ferritin)^6^** | 1.67 (1.10-2.54) | 0.017 | 357 | 109 |
|  | **Reduced Core + ferritin^6^** | 1.50 (0.96–2.34) | 0.078 | 357 | 109 |
| **Progression** | **Core** | 1.48 (1.07–2.03) | 0.017 | 440 | 202 |
|  | **Core + BSI** | 1.46 (1.06–2.01) | 0.02 | 440 | 202 |
|  | **Core + any neutropenia** | 1.46 (1.03–2.06) | 0.032 | 440 | 202 |
|  | **Core + infusion time period** | 1.45 (1.06–2.00) | 0.022 | 440 | 202 |
|  | **Core + high-risk disease** | 1.39 (1.01–1.92) | 0.044 | 440 | 202 |
|  | **Core + bridging therapy** | 1.47 (1.07–2.02) | 0.019 | 440 | 202 |
|  | **Core + prior auto** | 1.48 (1.07–2.03) | 0.016 | 440 | 202 |
|  | **Core + prior allo** | 1.48 (1.07–2.03) | 0.016 | 440 | 202 |
|  | **Core + sex** | 1.47 (1.07–2.03) | 0.017 | 440 | 202 |
|  | **Reduced Core (CRP)** | 1.54 (1.04-2.28) | 0.030 | 309 | 140 |
|  | **Reduced Core + CRP** | 1.44 (0.96–2.16) | 0.081 | 309 | 140 |
|  | **Reduced Core (ferritin)** | 1.48 (1.04-2.10) | 0.028 | 357 | 169 |
|  | **Reduced Core + ferritin** | 1.35 (0.93–1.97) | 0.113 | 357 | 169 |
| **Any CRS** | **Core** | 3.05 (1.59–6.29) | 0.001 | 440 | 322 |
|  | **Core + BSI** | 3.01 (1.57–6.22) | 0.002 | 440 | 322 |
|  | **Core + any neutropenia** | 2.63 (1.34–5.49) | 0.007 | 440 | 322 |
|  | **Core + infusion time period** | 3.07 (1.60–6.34) | 0.001 | 440 | 322 |
|  | **Core + high-risk disease** | 2.87 (1.48–5.98) | 0.003 | 440 | 322 |
|  | **Core + bridging therapy** | 2.91 (1.51–6.03) | 0.002 | 440 | 322 |
|  | **Core + prior auto** | 3.06 (1.60–6.31) | 0.001 | 440 | 322 |
|  | **Core + prior allo** | 3.06 (1.60–6.32) | 0.001 | 440 | 322 |
|  | **Core + sex** | 3.04 (1.58–6.26) | 0.001 | 440 | 322 |
|  | **Core + Anakinra prophylaxis** | 3.11 (1.62–6.42) | 0.001 | 440 | 322 |
|  | **Reduced Core (CRP)** | 2.14 (1.03-4.81) | 0.052 | 309 | 223 |
|  | **Reduced Core + CRP** | 1.89 (0.89–4.34) | 0.112 | 309 | 223 |
|  | **Reduced Core (ferritin)** | 2.14 (1.10-4.46) | 0.033 | 357 | 258 |
|  | **Reduced Core + ferritin** | 1.75 (0.88–3.72) | 0.125 | 357 | 258 |
| **Any ICANS** | **Core** | 1.89 (1.14–3.12) | 0.013 | 440 | 154 |
|  | **Core + BSI** | 1.85 (1.12–3.06) | 0.017 | 440 | 154 |
|  | **Core + any neutropenia** | 1.92 (1.13–3.26) | 0.016 | 440 | 154 |
|  | **Core + infusion time period** | 1.94 (1.17–3.22) | 0.01 | 440 | 154 |
|  | **Core + high-risk disease** | 1.81 (1.09–3.00) | 0.022 | 440 | 154 |
|  | **Core + bridging therapy** | 1.88 (1.14–3.11) | 0.014 | 440 | 154 |
|  | **Core + prior auto** | 1.91 (1.16–3.17) | 0.011 | 440 | 154 |
|  | **Core + prior allo** | 1.87 (1.13–3.10) | 0.015 | 440 | 154 |
|  | **Core + sex** | 1.88 (1.14–3.13) | 0.014 | 440 | 154 |
|  | **Core + Anakinra prophylaxis** | 1.89 (1.14–3.13) | 0.013 | 440 | 154 |
|  | **Reduced Core (CRP)** | 1.37 (0.74-2.52) | 0.307 | 309 | 104 |
|  | **Reduced Core + CRP** | 1.28 (0.67–2.41) | 0.455 | 309 | 104 |
|  | **Reduced Core (ferritin)** | 1.40 (0.80-2.44) | 0.232 | 357 | 129 |
|  | **Reduced Core + ferritin** | 1.55 (0.87–2.76) | 0.133 | 357 | 129 |
| Abbreviations: BSI, bloodstream infection; CAR-T, chimeric antigen receptor T-cell therapy; CI, confidence interval; CRP, C-reactive protein; CRS, cytokine release syndrome; ECOG, Eastern Cooperative Oncology Group; HCT, hematopoietic cell transplantation; HR, hazard ratio; ICANS, immune effector cell–associated neurotoxicity syndrome; LDH, lactate dehydrogenase; OR, odds ratio. Auto and allo denote autologous and allogeneic HCT, respectively.  ^1^Adjusted hazard ratios are reported for overall survival and progression and adjusted odds ratios are reported for any-grade CRS and ICANS.  ^2^Patient and event counts reflect the complete-case sample used for each model. Events represent deaths, progression events, or patients developing CRS or ICANS, respectively.  ^3^Core models adjusted for age (per 10-year increase), underlying hematologic malignancy–CAR-T product, ECOG performance status (≥2 vs <2), prior lines of therapy (per 1-line increase), and pre-lymphodepletion LDH (per 100 U/L increase). Each sensitivity model included all core covariates plus the single additional covariate listed.  ^4^Stratified by whether infusion occurred before vs on/after 01/01/2018.  ^5^High-risk disease was defined as ≥5% abnormal bone marrow cells pre-apheresis in patients with ALL; the presence of high-risk cytogenetics and/or extramedullary disease in patients with MM; and bulky disease prior to lymphodepletion (largest lymph node diameter ≥5 cm) in patients with CLL and NHL.  ^6^To isolate the effect of adjustment for CRP or ferritin, we created reduced core models restricted to the same complete-case populations as the corresponding biomarker-adjusted models but without adjustment for the respective biomarker. The “Reduced Core (CRP)” model reflects the reduced core model without adjustment for CRP, whereas the “Reduced Core + CRP” model incorporates adjustment for CRP. The same process was applied for the “Reduced Core (ferritin)” and “Reduced Core + ferritin” models. Both the reduced core and biomarker-adjusted models used a 4-level disease covariate in place of the 9-level disease–product covariate to minimize overfitting given the reduced numbers of subjects and events | | | | | |

| **Table S23. Sensitivity analyses of associations between pre-CAR-T DASC group and clinical outcomes** | | | | | | | | | |
| --- | --- | --- | --- | --- | --- | --- | --- | --- | --- |
|  | **DASC Group** | **Low** | | **Intermediate** | | **High** | |  |  |
| **Outcome** | **Model** | **HR/**  **OR (95% CI)^1^** | **p-value** | **HR/**  **OR (95% CI)^1^** | **p-value** | **HR/**  **OR (95% CI)^1^** | **p-value** | **N. Patients^2^** | **N. Events^2^** |
| **Overall survival** | **Core^3^** | 1.47 (0.87–2.50) | 0.152 | 2.39 (1.47–3.87) | <0.001 | 2.24 (1.39–3.59) | <0.001 | 440 | 131 |
|  | **Core + BSI** | 1.51 (0.89–2.56) | 0.128 | 2.38 (1.46–3.86) | <0.001 | 2.25 (1.40–3.62) | <0.001 | 440 | 131 |
|  | **Core + any neutropenia** | 1.44 (0.85–2.44) | 0.178 | 2.25 (1.37–3.68) | 0.001 | 1.85 (1.05–3.27) | 0.034 | 440 | 131 |
|  | **Core + infusion time period^4^** | 1.49 (0.87–2.52) | 0.143 | 2.42 (1.49–3.95) | <0.001 | 2.26 (1.40–3.63) | <0.001 | 440 | 131 |
|  | **Core + high-risk disease^5^** | 1.49 (0.88–2.52) | 0.14 | 2.34 (1.44–3.80) | <0.001 | 2.05 (1.28–3.29) | 0.003 | 440 | 131 |
|  | **Core + bridging therapy** | 1.45 (0.85–2.47) | 0.167 | 2.34 (1.44–3.79) | <0.001 | 2.17 (1.35–3.50) | 0.001 | 440 | 131 |
|  | **Core + prior auto** | 1.41 (0.83–2.40) | 0.208 | 2.19 (1.34–3.58) | 0.002 | 2.11 (1.31–3.39) | 0.002 | 440 | 131 |
|  | **Core + prior allo** | 1.48 (0.87–2.52) | 0.144 | 2.40 (1.48–3.89) | <0.001 | 2.23 (1.39–3.58) | <0.001 | 440 | 131 |
|  | **Core + sex** | 1.51 (0.89–2.57) | 0.123 | 2.30 (1.42–3.74) | <0.001 | 2.40 (1.48–3.87) | <0.001 | 440 | 131 |
|  | **Reduced Core (CRP)^6^** | 1.23 (0.65–2.35) | 0.526 | 2.38 (1.33–4.24) | 0.003 | 1.81 (1.01–3.26) | 0.047 | 309 | 89 |
|  | **Reduced**  **Core + CRP^6^** | 1.24 (0.65–2.36) | 0.516 | 2.28 (1.27–4.10) | 0.006 | 1.61 (0.86–3.00) | 0.137 | 309 | 89 |
|  | **Reduced Core (ferritin)^6^** | 1.35 (0.76–2.39) | 0.313 | 2.49 (1.51–4.11) | <0.001 | 1.83 (1.07–3.14) | 0.028 | 357 | 109 |
|  | **Reduced**  **Core + ferritin^6^** | 1.35 (0.76–2.40) | 0.306 | 2.36 (1.41–3.93) | 0.001 | 1.69 (0.97–2.95) | 0.065 | 357 | 109 |
| **Progression** | **Core** | 1.25 (0.83–1.88) | 0.281 | 1.70 (1.14–2.54) | 0.009 | 1.72 (1.16–2.54) | 0.007 | 440 | 202 |
|  | **Core + BSI** | 1.25 (0.83–1.89) | 0.276 | 1.69 (1.14–2.53) | 0.01 | 1.71 (1.16–2.53) | 0.007 | 440 | 202 |
|  | **Core + any neutropenia** | 1.27 (0.84–1.91) | 0.261 | 1.75 (1.16–2.62) | 0.007 | 1.89 (1.16–3.05) | 0.01 | 440 | 202 |
|  | **Core + infusion time period** | 1.23 (0.82–1.86) | 0.314 | 1.67 (1.12–2.49) | 0.012 | 1.69 (1.14–2.51) | 0.009 | 440 | 202 |
|  | **Core + high-risk disease** | 1.28 (0.85–1.92) | 0.235 | 1.67 (1.12–2.49) | 0.012 | 1.59 (1.07–2.37) | 0.021 | 440 | 202 |
|  | **Core + bridging therapy** | 1.24 (0.83–1.87) | 0.298 | 1.69 (1.13–2.52) | 0.011 | 1.68 (1.13–2.51) | 0.01 | 440 | 202 |
|  | **Core + prior auto** | 1.25 (0.83–1.89) | 0.276 | 1.72 (1.15–2.57) | 0.009 | 1.73 (1.17–2.56) | 0.006 | 440 | 202 |
|  | **Core + prior allo** | 1.25 (0.83–1.89) | 0.278 | 1.71 (1.15–2.56) | 0.008 | 1.71 (1.16–2.53) | 0.007 | 440 | 202 |
|  | **Core + sex** | 1.25 (0.83–1.89) | 0.275 | 1.70 (1.14–2.53) | 0.009 | 1.73 (1.17–2.57) | 0.006 | 440 | 202 |
|  | **Reduced Core (CRP)** | 1.16 (0.70–1.93) | 0.552 | 2.18 (1.34–3.53) | 0.002 | 2.01 (1.28–3.16) | 0.003 | 309 | 140 |
|  | **Reduced**  **Core + CRP** | 1.17 (0.71–1.93) | 0.543 | 2.12 (1.30–3.46) | 0.003 | 1.91 (1.19–3.06) | 0.007 | 309 | 140 |
|  | **Reduced Core (ferritin)** | 1.17 (0.75–1.84) | 0.485 | 1.91 (1.25–2.91) | 0.003 | 1.68 (1.09–2.58) | 0.018 | 357 | 169 |
|  | **Reduced**  **Core + ferritin** | 1.18 (0.75–1.85) | 0.471 | 1.83 (1.19–2.81) | 0.006 | 1.58 (1.01–2.45) | 0.044 | 357 | 169 |
| **Any CRS** | **Core** | 1.88 (0.96–3.85) | 0.073 | 1.66 (0.85–3.40) | 0.152 | 3.39 (1.56–8.26) | 0.004 | 440 | 322 |
|  | **Core + BSI** | 1.86 (0.96–3.82) | 0.076 | 1.67 (0.85–3.42) | 0.147 | 3.46 (1.58–8.46) | 0.003 | 440 | 322 |
|  | **Core + any neutropenia** | 1.80 (0.92–3.71) | 0.096 | 1.55 (0.78–3.19) | 0.22 | 2.50 (1.01–6.75) | 0.056 | 440 | 322 |
|  | **Core + infusion time period** | 1.88 (0.97–3.86) | 0.071 | 1.67 (0.85–3.43) | 0.146 | 3.42 (1.57–8.33) | 0.004 | 440 | 322 |
|  | **Core + high-risk disease** | 1.94 (0.99–3.98) | 0.061 | 1.68 (0.84–3.48) | 0.15 | 3.03 (1.37–7.49) | 0.01 | 440 | 322 |
|  | **Core + bridging therapy** | 1.85 (0.95–3.82) | 0.081 | 1.59 (0.81–3.28) | 0.191 | 3.11 (1.42–7.62) | 0.007 | 440 | 322 |
|  | **Core + prior auto** | 1.89 (0.97–3.87) | 0.07 | 1.71 (0.86–3.53) | 0.135 | 3.46 (1.58–8.47) | 0.003 | 440 | 322 |
|  | **Core + prior allo** | 1.86 (0.95–3.81) | 0.079 | 1.66 (0.85–3.41) | 0.15 | 3.44 (1.58–8.39) | 0.003 | 440 | 322 |
|  | **Core + sex** | 1.90 (0.98–3.90) | 0.068 | 1.64 (0.83–3.36) | 0.163 | 3.45 (1.58–8.43) | 0.003 | 440 | 322 |
|  | **Core + Anakinra prophylaxis** | 1.91 (0.98–3.91) | 0.067 | 1.70 (0.86–3.49) | 0.134 | 3.44 (1.58–8.37) | 0.003 | 440 | 322 |
|  | **Reduced Core (CRP)** | 2.03 (0.95–4.68) | 0.08 | 1.41 (0.64–3.30) | 0.406 | 3.60 (1.47–10.27) | 0.009 | 309 | 223 |
|  | **Reduced**  **Core + CRP** | 1.99 (0.93–4.60) | 0.09 | 1.34 (0.61–3.14) | 0.481 | 3.21 (1.28–9.30) | 0.019 | 309 | 223 |
|  | **Reduced Core (ferritin)** | 1.93 (0.96–4.15) | 0.076 | 1.27 (0.63–2.63) | 0.514 | 2.89 (1.26–7.53) | 0.018 | 357 | 258 |
|  | **Reduced**  **Core + ferritin** | 1.86 (0.92–4.01) | 0.097 | 1.08 (0.53–2.27) | 0.832 | 2.31 (0.98–6.14) | 0.071 | 357 | 258 |
| **Any ICANS** | **Core** | 1.47 (0.80–2.69) | 0.212 | 1.16 (0.62–2.15) | 0.629 | 1.13 (0.60–2.09) | 0.696 | 440 | 154 |
|  | **Core + BSI** | 1.46 (0.79–2.65) | 0.22 | 1.16 (0.62–2.14) | 0.633 | 1.11 (0.59–2.06) | 0.741 | 440 | 154 |
|  | **Core + any neutropenia** | 1.44 (0.78–2.63) | 0.235 | 1.13 (0.59–2.11) | 0.709 | 1.02 (0.48–2.14) | 0.958 | 440 | 154 |
|  | **Core + infusion time period** | 1.48 (0.81–2.69) | 0.202 | 1.19 (0.63–2.20) | 0.587 | 1.15 (0.61–2.14) | 0.657 | 440 | 154 |
|  | **Core + high-risk disease** | 1.51 (0.82–2.76) | 0.182 | 1.16 (0.62–2.15) | 0.632 | 1.03 (0.54–1.93) | 0.918 | 440 | 154 |
|  | **Core + bridging therapy** | 1.46 (0.80–2.66) | 0.214 | 1.16 (0.62–2.14) | 0.647 | 1.12 (0.59–2.08) | 0.728 | 440 | 154 |
|  | **Core + prior auto** | 1.48 (0.81–2.70) | 0.2 | 1.21 (0.64–2.24) | 0.557 | 1.17 (0.62–2.18) | 0.618 | 440 | 154 |
|  | **Core + prior allo** | 1.50 (0.81–2.73) | 0.19 | 1.16 (0.62–2.15) | 0.633 | 1.11 (0.59–2.06) | 0.733 | 440 | 154 |
|  | **Core + sex** | 1.51 (0.82–2.77) | 0.181 | 1.11 (0.59–2.06) | 0.744 | 1.19 (0.63–2.21) | 0.584 | 440 | 154 |
|  | **Core + Anakinra prophylaxis** | 1.47 (0.80–2.67) | 0.213 | 1.16 (0.62–2.15) | 0.632 | 1.13 (0.60–2.10) | 0.698 | 440 | 154 |
|  | **Reduced Core (CRP)** | 1.93 (0.96–4.15) | 0.076 | 1.27 (0.63–2.63) | 0.514 | 2.89 (1.26–7.53) | 0.018 | 357 | 258 |
|  | **Reduced**  **Core + CRP** | 1.04 (0.51–2.06) | 0.919 | 0.74 (0.33–1.59) | 0.452 | 0.58 (0.25–1.26) | 0.179 | 309 | 104 |
|  | **Reduced Core (ferritin)** | 1.38 (0.72–2.59) | 0.323 | 1.03 (0.52–1.98) | 0.94 | 0.88 (0.44–1.72) | 0.717 | 357 | 129 |
|  | **Reduced**  **Core + ferritin** | 1.39 (0.73–2.63) | 0.306 | 1.08 (0.54–2.10) | 0.831 | 0.94 (0.46–1.86) | 0.864 | 357 | 129 |
| Abbreviations: DASC, days of antibiotic spectrum coverage; BSI, bloodstream infection; CAR-T, chimeric antigen receptor T-cell therapy; CI, confidence interval; CRP, C-reactive protein; CRS, cytokine release syndrome; ECOG, Eastern Cooperative Oncology Group; HCT, hematopoietic cell transplantation; HR, hazard ratio; ICANS, immune effector cell–associated neurotoxicity syndrome; LDH, lactate dehydrogenase; OR, odds ratio. Auto and allo denote autologous and allogeneic HCT, respectively.  ^1^Adjusted hazard ratios are reported for overall survival and progression and adjusted odds ratios are reported for any-grade CRS and ICANS.  ^2^Patient and event counts reflect the complete-case sample used for each model. Events represent deaths, progression events, or patients developing CRS or ICANS, respectively.  ^3^Core models adjusted for age (per 10-year increase), underlying hematologic malignancy–CAR-T product, ECOG performance status (≥2 vs <2), prior lines of therapy (per 1-line increase), and pre-lymphodepletion LDH (per 100 U/L increase). Each sensitivity model included all core covariates plus the single additional covariate listed.  ^4^Stratified by whether infusion occurred before vs on/after 01/01/2018.  ^5^High-risk disease was defined as ≥5% abnormal bone marrow cells pre-apheresis in patients with ALL; the presence of high-risk cytogenetics and/or extramedullary disease in patients with MM; and bulky disease prior to lymphodepletion (largest lymph node diameter ≥5 cm) in patients with CLL and NHL.  ^6^To isolate the effect of adjustment for CRP or ferritin, we created reduced core models restricted to the same complete-case populations as the corresponding biomarker-adjusted models but without adjustment for the respective biomarker. The “Reduced Core (CRP)” model reflects the reduced core model without adjustment for CRP, whereas the “Reduced Core + CRP” model incorporates adjustment for CRP. The same process was applied for the “Reduced Core (ferritin)” and “Reduced Core + ferritin” models. Both the reduced core and biomarker-adjusted models used a 4-level disease covariate in place of the 9-level disease–product covariate to minimize overfitting given the reduced numbers of subjects and events | | | | | | | | | |

| **Table S24. Univariate and multivariate regression results for associations between pre-CAR-T selected broad-spectrum antibiotic exposure and peak log_10_ CAR-T transgene copies/μg DNA^1^** | | | | |
| --- | --- | --- | --- | --- |
| **Covariate** | **Univariate β (95% CI)** | **p-value** | **Adjusted β (95% CI)** | **p-value** |
| **Selected broad-spectrum antibiotic exposure pre-CAR-T** |  |  |  |  |
| Exposed | 0.10 (−0.33–0.53) | 0.645 | −0.05 (−0.42–0.33) | 0.811 |
| Not Exposed | Reference | — | Reference | — |
| **Age (per 10-year increase)** | 0.06 (−0.09–0.21) | 0.433 | −0.08 (−0.24–0.08) | 0.308 |
| **Underlying hematologic malignancy / CAR-T product** ^1^ |  |  |  |  |
| ALL - JCAR014 | Reference | — | Reference | — |
| CLL - JCAR014 | 0.31 (−0.22–0.83) | 0.252 | 0.40 (−0.27–1.06) | 0.241 |
| Multiple Myeloma - tEGFR+ BCMA | 1.23 (0.70–1.76) | <0.001 | 0.83 (−0.50–2.16) | 0.217 |
| NHL - JCAR014 | −0.22 (−0.71–0.26) | 0.361 | −0.09 (−0.70–0.52) | 0.77 |
| **ECOG performance status** |  |  |  |  |
| ≥ 2 | 0.48 (−0.12–1.08) | 0.117 | 0.10 (−0.45–0.65) | 0.734 |
| < 2 | Reference | — | Reference | — |
| **Prior lines of therapy (per 1-line increase)** | 0.09 (0.04–0.15) | 0.001 | −0.02 (−0.08–0.04) | 0.514 |
| **Pre-lymphodepletion LDH (per 100 U/L)** | −0.04 (−0.09–0.02) | 0.181 | −0.02 (−0.06–0.03) | 0.441 |
| **CAR-T cell dose (per log_10_ cells/kg increase)** | 0.56 (0.38–0.73) | <0.001 | 0.19 (−0.26–0.64) | 0.411 |
| **Received Corticosteroids^2^** |  |  |  |  |
| Yes | 1.17 (0.77–1.57) | <0.001 | 0.78 (0.37–1.19) | <0.001 |
| No | Reference | — | Reference | — |
| Abbreviations: CAR-T, chimeric antigen receptor T cell therapy; HR, hazard ratio; CI, confidence interval; ALL, acute lymphoblastic leukemia; CLL, chronic lymphocytic leukemia; NHL, non-Hodgkin’s lymphoma; HCT, hematopoietic cell transplant.  ^1^ Linear regression was used to model associations between predictor variables and individual patients’ peak log10 CAR-T transgene copies/μg DNA1between days 10-14 post-infusion.  ^2^Corticosteroids were considered if administered within days 0-9 post-CAR-T. | | | | |

| **Table S25. Univariate and multivariate regression results for associations between pre-CAR-T selected broad-spectrum antibiotic exposure and peak log_10_ CD4+ CAR-T cell count^1^** | | | | |
| --- | --- | --- | --- | --- |
| **Covariate** | **Univariate β (95% CI)** | **p-value** | **Adjusted β (95% CI)** | **p-value** |
| **Selected broad-spectrum antibiotic exposure pre-CAR-T** |  |  |  |  |
| Exposed | −0.03 (−0.42–0.36) | 0.871 | −0.17 (−0.54–0.20) | 0.367 |
| Not Exposed | Reference | — | Reference | — |
| **Age (per 10-year increase)** | 0.08 (−0.05–0.20) | 0.217 | −0.04 (−0.18–0.10) | 0.558 |
| **Underlying hematologic malignancy / CAR-T product** ^1^ |  |  |  |  |
| ALL - JCAR014 | Reference | — | Reference | — |
| CLL - JCAR014 | 0.40 (−0.04–0.85) | 0.075 | 0.35 (−0.20–0.91) | 0.209 |
| Multiple Myeloma - tEGFR+ BCMA | 1.29 (0.70–1.88) | <0.001 | 0.61 (−0.60–1.83) | 0.319 |
| NHL - JCAR014 | 0.17 (−0.23–0.57) | 0.408 | 0.20 (−0.30–0.71) | 0.43 |
| **ECOG performance status** |  |  |  |  |
| ≥ 2 | 0.32 (−0.25–0.90) | 0.268 | 0.04 (−0.54–0.61) | 0.902 |
| < 2 | Reference | — | Reference | — |
| **Prior lines of therapy (per 1-line increase)** | 0.09 (0.03–0.14) | 0.002 | 0.02 (−0.05–0.09) | 0.53 |
| **Pre-lymphodepletion LDH (per 100 U/L)** | 0.01 (−0.03–0.06) | 0.558 | 0.02 (−0.02–0.07) | 0.328 |
| **CAR-T cell dose (per log_10_ cells/kg increase)** | 0.46 (0.26–0.66) | <0.001 | 0.20 (−0.20–0.59) | 0.319 |
| **Received Corticosteroids^2^** |  |  |  |  |
| Yes | 0.87 (0.46–1.28) | <0.001 | 0.70 (0.27–1.13) | 0.002 |
| No | Reference | — | Reference | — |
| Abbreviations: CAR-T, chimeric antigen receptor T cell therapy; HR, hazard ratio; CI, confidence interval; ALL, acute lymphoblastic leukemia; CLL, chronic lymphocytic leukemia; NHL, non-Hodgkin’s lymphoma; HCT, hematopoietic cell transplant.  ^1^Linear regression was used to model associations between predictor variables and individual patients’ peak log_10_ CD4+ CAR-T count (cells/µL) between days 10-14 post-infusion.  ^2^Corticosteroids were considered if administered within days 0-9 post-CAR-T. | | | | |

| **Table S26. Univariate and multivariate regression results for associations between pre-CAR-T selected broad-spectrum antibiotic exposure and peak log_10_ CD8+ CAR-T cell count^1^** | | | | |
| --- | --- | --- | --- | --- |
| **Covariate** | **Univariate β (95% CI)** | **p-value** | **Adjusted β (95% CI)** | **p-value** |
| **Selected broad-spectrum antibiotic exposure pre-CAR-T** |  |  |  |  |
| Exposed | −0.14 (−0.58–0.30) | 0.523 | −0.27 (−0.70–0.16) | 0.215 |
| Not Exposed | Reference | — | Reference | — |
| **Age (per 10-year increase)** | 0.06 (−0.08–0.20) | 0.435 | −0.05 (−0.21–0.11) | 0.551 |
| **Underlying hematologic malignancy / CAR-T product** ^1^ |  |  |  |  |
| ALL - JCAR014 | Reference | — | Reference | — |
| CLL - JCAR014 | 0.40 (−0.11–0.92) | 0.126 | 0.35 (−0.29–0.99) | 0.281 |
| Multiple Myeloma - tEGFR+ BCMA | 0.94 (0.25–1.62) | 0.008 | 0.25 (−1.15–1.65) | 0.726 |
| NHL - JCAR014 | −0.09 (−0.55–0.38) | 0.715 | −0.04 (−0.63–0.54) | 0.884 |
| **ECOG performance status** |  |  |  |  |
| ≥ 2 | 0.08 (−0.57–0.74) | 0.802 | −0.10 (−0.76–0.57) | 0.776 |
| < 2 | Reference | — | Reference | — |
| **Prior lines of therapy (per 1-line increase)** | 0.07 (0.01–0.13) | 0.03 | 0.02 (−0.06–0.10) | 0.643 |
| **Pre-lymphodepletion LDH (per 100 U/L)** | −0.005 (−0.059–0.049) | 0.859 | 0.002 (−0.050–0.054) | 0.946 |
| **CAR-T cell dose (per log_10_ cells/kg increase)** | 0.37 (0.13–0.60) | 0.003 | 0.21 (−0.24–0.67) | 0.361 |
| **Received Corticosteroids^2^** |  |  |  |  |
| Yes | 1.04 (0.58–1.50) | <0.001 | 0.87 (0.37–1.37) | <0.001 |
| No | Reference | — | Reference | — |
| Abbreviations: CAR-T, chimeric antigen receptor T cell therapy; HR, hazard ratio; CI, confidence interval; ALL, acute lymphoblastic leukemia; CLL, chronic lymphocytic leukemia; NHL, non-Hodgkin’s lymphoma; HCT, hematopoietic cell transplant.  ^1^Linear regression was used to model associations between predictor variables and individual patients’ peak log_10_ CD8+ CAR-T count (cells/µL) between days 10-14 post-infusion.  ^2^Corticosteroids were considered if administered within days 0-9 post-CAR-T. | | | | |

| **Table S27. Univariate and multivariate regression results for associations between pre-CAR-T DASC score and peak log_10_ CAR-T transgene copies/μg DNA^1^** | | | | |
| --- | --- | --- | --- | --- |
| **Covariate** | **Univariate β (95% CI)** | **p-value** | **Adjusted β (95% CI)** | **p-value** |
| **Pre-CAR-T DASC score** |  |  |  |  |
| Low | 0.16 (−0.35–0.68) | 0.532 | 0.10 (−0.34–0.55) | 0.645 |
| Intermediate | −0.23 (−0.74–0.28) | 0.368 | −0.07 (−0.52–0.37) | 0.773 |
| High | 0.04 (−0.51–0.58) | 0.898 | 0.004 (−0.472–0.481) | 0.986 |
| None | Reference | — | Reference | — |
| **Age (per 10-year increase)** | 0.06 (−0.09–0.21) | 0.433 | −0.08 (−0.24–0.08) | 0.328 |
| **Underlying hematologic malignancy / CAR-T product** ^1^ |  |  |  |  |
| ALL - JCAR014 | Reference | — | Reference | — |
| CLL - JCAR014 | 0.31 (−0.22–0.83) | 0.252 | 0.37 (−0.30–1.04) | 0.274 |
| Multiple Myeloma - tEGFR+ BCMA | 1.23 (0.70–1.76) | <0.001 | 0.81 (−0.54–2.17) | 0.237 |
| NHL - JCAR014 | −0.22 (−0.71–0.26) | 0.361 | −0.12 (−0.74–0.51) | 0.714 |
| **ECOG performance status** |  |  |  |  |
| ≥ 2 | 0.48 (−0.12–1.08) | 0.117 | 0.10 (−0.46–0.66) | 0.726 |
| < 2 | Reference | — | Reference | — |
| **Prior lines of therapy (per 1-line increase)** | 0.09 (0.04–0.15) | 0.001 | −0.02 (−0.09–0.04) | 0.466 |
| **Pre-lymphodepletion LDH (per 100 U/L)** | −0.04 (−0.09–0.02) | 0.181 | −0.02 (−0.07–0.03) | 0.446 |
| **CAR-T cell dose (per log_10_ cells/kg increase)** | 0.56 (0.38–0.73) | <0.001 | 0.19 (−0.27–0.64) | 0.421 |
| **Received Corticosteroids^2^** |  |  |  |  |
| Yes | 1.17 (0.77–1.57) | <0.001 | 0.78 (0.37–1.19) | <0.001 |
| No | Reference | — | Reference | — |
| Abbreviations: CAR-T, chimeric antigen receptor T cell therapy; DASC, days of antibiotic spectrum coverage; HR, hazard ratio; CI, confidence interval; ALL, acute lymphoblastic leukemia; CLL, chronic lymphocytic leukemia; NHL, non-Hodgkin’s lymphoma; HCT, hematopoietic cell transplant.  ^1^ Linear regression was used to model associations between predictor variables and individual patients’ peak log10 CAR-T transgene copies/μg DNA1between days 10-14 post-infusion.  ^2^Corticosteroids were considered if administered within days 0-9 post-CAR-T. | | | | |

| **Table S28. Univariate and multivariate regression results for associations between pre-CAR-T DASC score and peak log_10_ CD4+ CAR-T cell count^1^** | | | | |
| --- | --- | --- | --- | --- |
| **Covariate** | **Univariate β (95% CI)** | **p-value** | **Adjusted β (95% CI)** | **p-value** |
| **Pre-CAR-T DASC score** |  |  |  |  |
| Low | 0.30 (−0.18–0.78) | 0.225 | 0.09 (−0.37–0.56) | 0.692 |
| Intermediate | −0.31 (−0.78–0.17) | 0.203 | −0.35 (−0.82–0.11) | 0.137 |
| High | −0.11 (−0.58–0.36) | 0.644 | −0.22 (−0.66–0.22) | 0.331 |
| None | Reference | — | Reference | — |
| **Age (per 10-year increase)** | 0.08 (−0.05–0.20) | 0.217 | −0.03 (−0.17–0.10) | 0.633 |
| **Underlying hematologic malignancy / CAR-T product** ^1^ |  |  |  |  |
| ALL - JCAR014 | Reference | — | Reference | — |
| CLL - JCAR014 | 0.40 (−0.04–0.85) | 0.075 | 0.30 (−0.25–0.86) | 0.281 |
| Multiple Myeloma - tEGFR+ BCMA | 1.29 (0.70–1.88) | <0.001 | 0.48 (−0.75–1.70) | 0.443 |
| NHL - JCAR014 | 0.17 (−0.23–0.57) | 0.408 | 0.13 (−0.39–0.64) | 0.628 |
| **ECOG performance status** |  |  |  |  |
| ≥ 2 | 0.32 (−0.25–0.90) | 0.268 | 0.01 (−0.57–0.59) | 0.965 |
| < 2 | Reference | — | Reference | — |
| **Prior lines of therapy (per 1-line increase)** | 0.09 (0.03–0.14) | 0.002 | 0.01 (−0.05–0.08) | 0.696 |
| **Pre-lymphodepletion LDH (per 100 U/L)** | 0.01 (−0.03–0.06) | 0.558 | 0.03 (−0.02–0.07) | 0.239 |
| **CAR-T cell dose (per log_10_ cells/kg increase)** | 0.46 (0.26–0.66) | <0.001 | 0.23 (−0.17–0.62) | 0.258 |
| **Received Corticosteroids^2^** |  |  |  |  |
| Yes | 0.87 (0.46–1.28) | <0.001 | 0.71 (0.28–1.14) | 0.001 |
| No | Reference | — | Reference | — |
| Abbreviations: CAR-T, chimeric antigen receptor T cell therapy; DASC, days of antibiotic spectrum coverage; HR, hazard ratio; CI, confidence interval; ALL, acute lymphoblastic leukemia; CLL, chronic lymphocytic leukemia; NHL, non-Hodgkin’s lymphoma; HCT, hematopoietic cell transplant.  ^1^Linear regression was used to model associations between predictor variables and individual patients’ peak log_10_ CD4+ CAR-T count (cells/µL) between days 10-14 post-infusion.  ^2^Corticosteroids were considered if administered within days 0-9 post-CAR-T. | | | | |

| **Table S29. Univariate and multivariate regression results for associations between pre-CAR-T DASC score and peak log_10_ CD8+ CAR-T cell count^1^** | | | | |
| --- | --- | --- | --- | --- |
| **Covariate** | **Univariate β (95% CI)** | **p-value** | **Adjusted β (95% CI)** | **p-value** |
| **Pre-CAR-T DASC score** |  |  |  |  |
| Low | 0.28 (−0.26–0.82) | 0.307 | 0.18 (−0.35–0.72) | 0.504 |
| Intermediate | −0.40 (−0.94–0.13) | 0.141 | −0.44 (−0.98–0.09) | 0.104 |
| High | 0.08 (−0.45–0.61) | 0.769 | −0.06 (−0.57–0.45) | 0.803 |
| None | Reference | — | Reference | — |
| **Age (per 10-year increase)** | 0.06 (−0.08–0.20) | 0.435 | −0.03 (−0.19–0.12) | 0.672 |
| **Underlying hematologic malignancy / CAR-T product** ^1^ |  |  |  |  |
| ALL - JCAR014 | Reference | — | Reference | — |
| CLL - JCAR014 | 0.40 (−0.11–0.92) | 0.126 | 0.27 (−0.37–0.92) | 0.402 |
| Multiple Myeloma - tEGFR+ BCMA | 0.94 (0.25–1.62) | 0.008 | 0.11 (−1.31–1.52) | 0.883 |
| NHL - JCAR014 | −0.09 (−0.55–0.38) | 0.715 | −0.14 (−0.73–0.46) | 0.645 |
| **ECOG performance status** |  |  |  |  |
| ≥ 2 | 0.08 (−0.57–0.74) | 0.802 | −0.14 (−0.81–0.53) | 0.686 |
| < 2 | Reference | — | Reference | — |
| **Prior lines of therapy (per 1-line increase)** | 0.07 (0.01–0.13) | 0.03 | 0.002 (−0.075–0.079) | 0.963 |
| **Pre-lymphodepletion LDH (per 100 U/L)** | −0.005 (−0.059–0.049) | 0.859 | 0.008 (−0.045–0.061) | 0.768 |
| **CAR-T cell dose (per log_10_ cells/kg increase)** | 0.37 (0.13–0.60) | 0.003 | 0.25 (−0.21–0.71) | 0.284 |
| **Received Corticosteroids^2^** |  |  |  |  |
| Yes | 1.04 (0.58–1.50) | <0.001 | 0.85 (0.35–1.35) | <0.001 |
| No | Reference | — | Reference | — |
| Abbreviations: CAR-T, chimeric antigen receptor T cell therapy; DASC, days of antibiotic spectrum coverage; HR, hazard ratio; CI, confidence interval; ALL, acute lymphoblastic leukemia; CLL, chronic lymphocytic leukemia; NHL, non-Hodgkin’s lymphoma; HCT, hematopoietic cell transplant.  ^1^Linear regression was used to model associations between predictor variables and individual patients’ peak log_10_ CD8+ CAR-T count (cells/µL) between days 10-14 post-infusion.  ^2^Corticosteroids were considered if administered within days 0-9 post-CAR-T. | | | | |

***Figure S1. Antibiotic exposure before and after CAR-T***

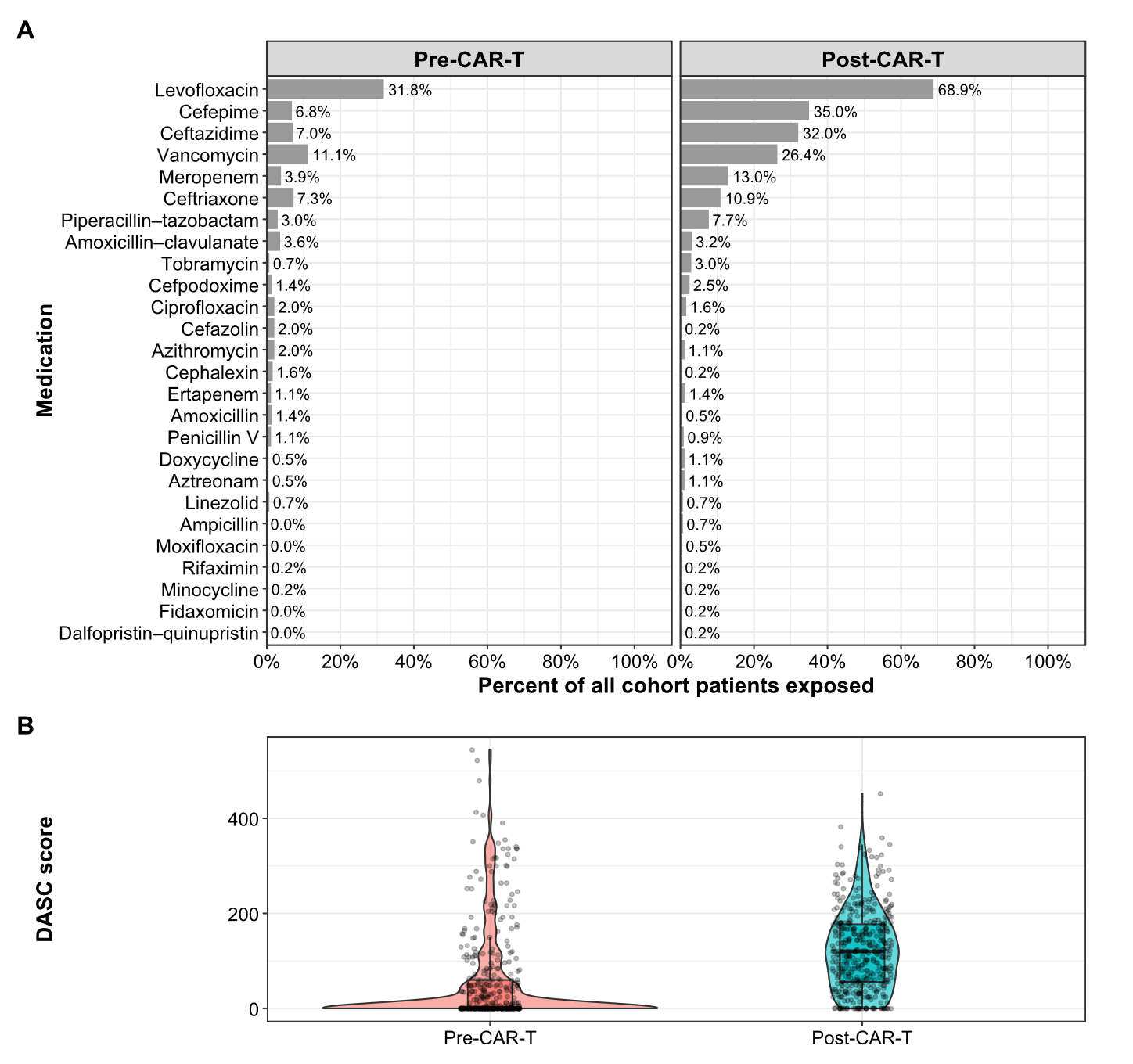
***A.*** *Bar plots depict the percent of all patients (n=440) exposed to different antibiotic agents in the 28 days prior to CAR-T infusion and the 14 days following CAR-T infusion.* ***B.*** *Violin plots depict the distribution of days of antibiotic spectrum coverage (DASC) scores in the 28 days prior to CAR-T infusion and 14 days following CAR-T infusion.*

***Figure S2. Sensitivity analyses of associations between pre-CAR-T* selected broad-spectrum antibiotic exposure *and clinical outcomes***

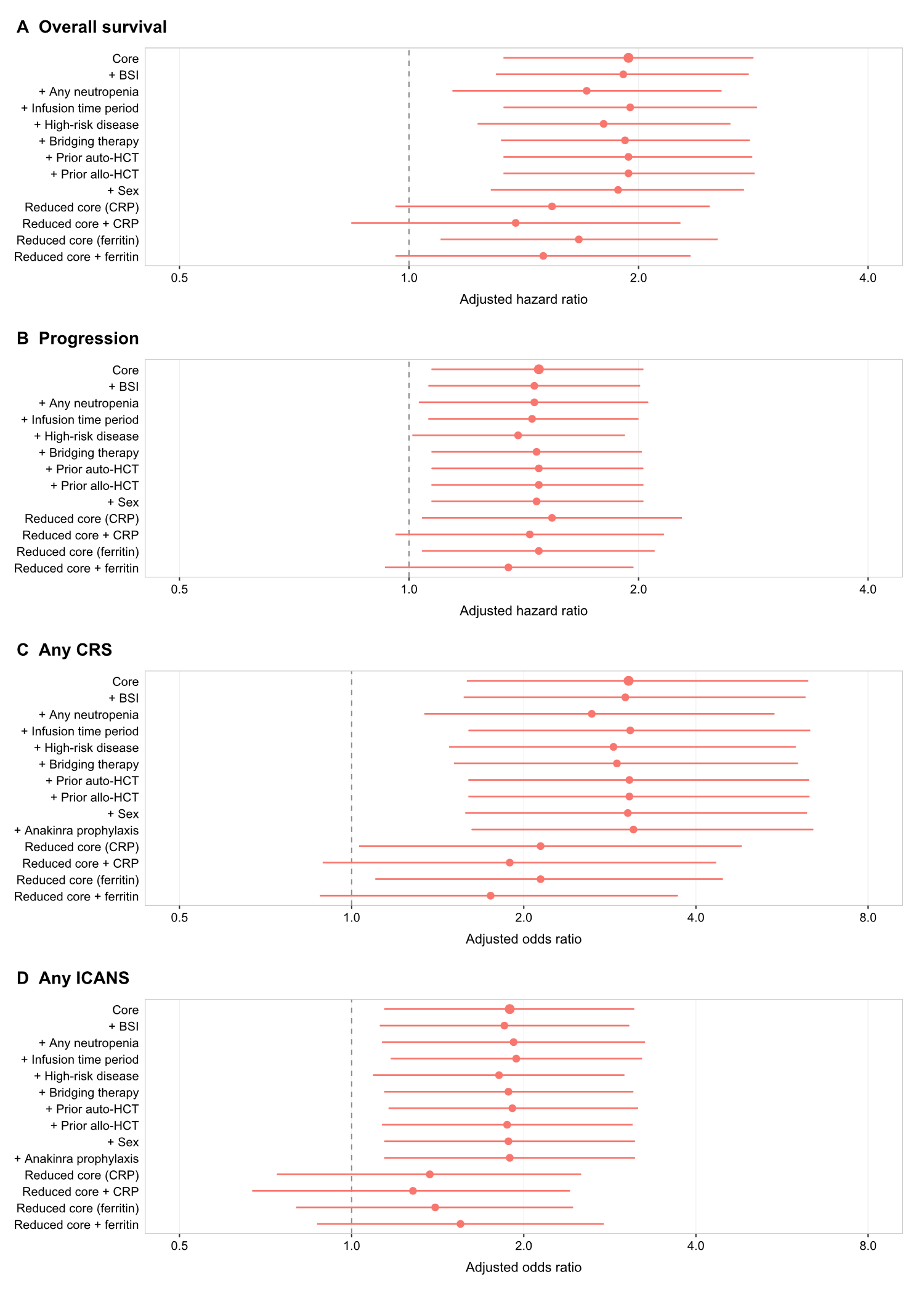

*Panels show* ***(A)*** *overall survival,* ***(B)*** *progression,* ***(C)*** *any-grade CRS, and* ***(D)*** *any-grade ICANS. Points indicate adjusted hazard ratios for overall survival and progression and adjusted odds ratios for CRS and ICANS; horizontal lines indicate 95% confidence intervals. Patients exposed to* selected broad-spectrum antibiotic exposure *were compared with unexposed patients. The dashed vertical line indicates an HR/OR of 1; shaded rows indicate core models.* *Core models adjusted for age, underlying hematologic malignancy–CAR-T product, ECOG performance status (≥2 vs <2), prior lines of therapy, and pre-lymphodepletion LDH (per 100 U/L increase). Each sensitivity model added the indicated covariate. Models used complete cases for their included variables. To isolate the effect of adjustment for CRP or ferritin, we created reduced core models restricted to the same complete-case populations as the corresponding biomarker-adjusted models but without adjustment for the respective biomarker. The “Reduced Core (CRP)” model reflects the reduced core model without adjustment for CRP, whereas the “Reduced Core + CRP” model incorporates adjustment for CRP. The same process was applied for the “Reduced Core (ferritin)” and “Reduced Core + ferritin” models. Both the reduced core and biomarker-adjusted models used a 4-level disease covariate in place of the 9-level disease–product covariate to minimize overfitting given the reduced numbers of subjects and events.*

***Figure S3. Sensitivity analyses of associations between pre-CAR-T DASC score group and clinical outcomes***

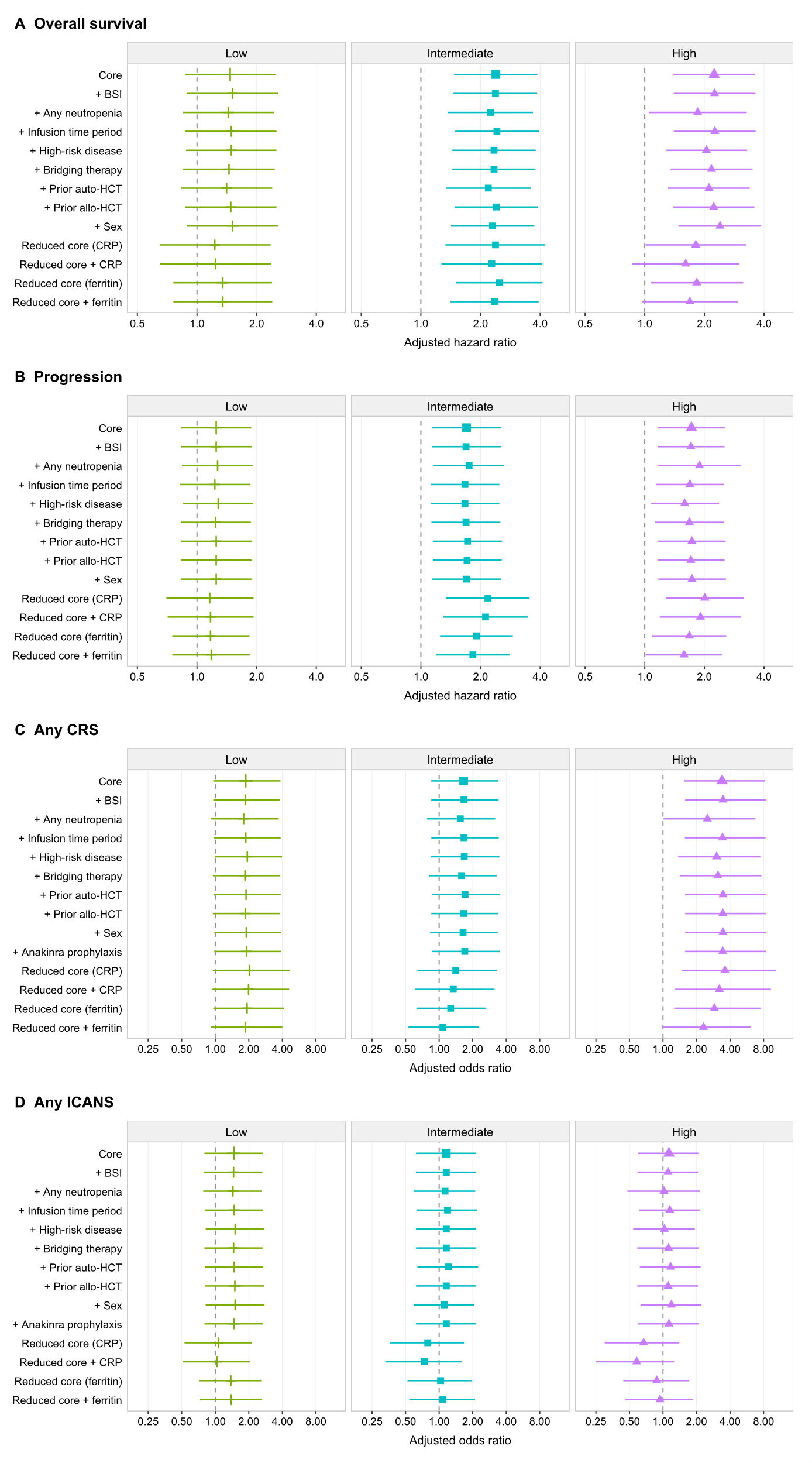

*Panels show* ***(A)*** *overall survival,* ***(B)*** *progression,* ***(C)*** *any-grade CRS, and* ***(D)*** *any-grade ICANS. Points indicate adjusted hazard ratios for overall survival and progression and adjusted odds ratios for CRS and ICANS; horizontal lines indicate 95% confidence intervals. Low, intermediate, and high DASC groups were compared with DASC = 0.* *Core models adjusted for age, underlying hematologic malignancy–CAR-T product, ECOG performance status (≥2 vs <2), prior lines of therapy, and pre-lymphodepletion. Each sensitivity model added the indicated covariate. Models used complete cases for their included variables. To isolate the effect of adjustment for CRP or ferritin, we created reduced core models restricted to the same complete-case populations as the corresponding biomarker-adjusted models but without adjustment for the respective biomarker. The “Reduced Core (CRP)” model reflects the reduced core model without adjustment for CRP, whereas the “Reduced Core + CRP” model incorporates adjustment for CRP. The same process was applied for the “Reduced Core (ferritin)” and “Reduced Core + ferritin” models. Both the reduced core and biomarker-adjusted models used a 4-level disease covariate in place of the 9-level disease–product covariate to minimize overfitting given the reduced numbers of subjects and events.*

***Figure S4. CAR-T cell persistence kinetics by DASC score***

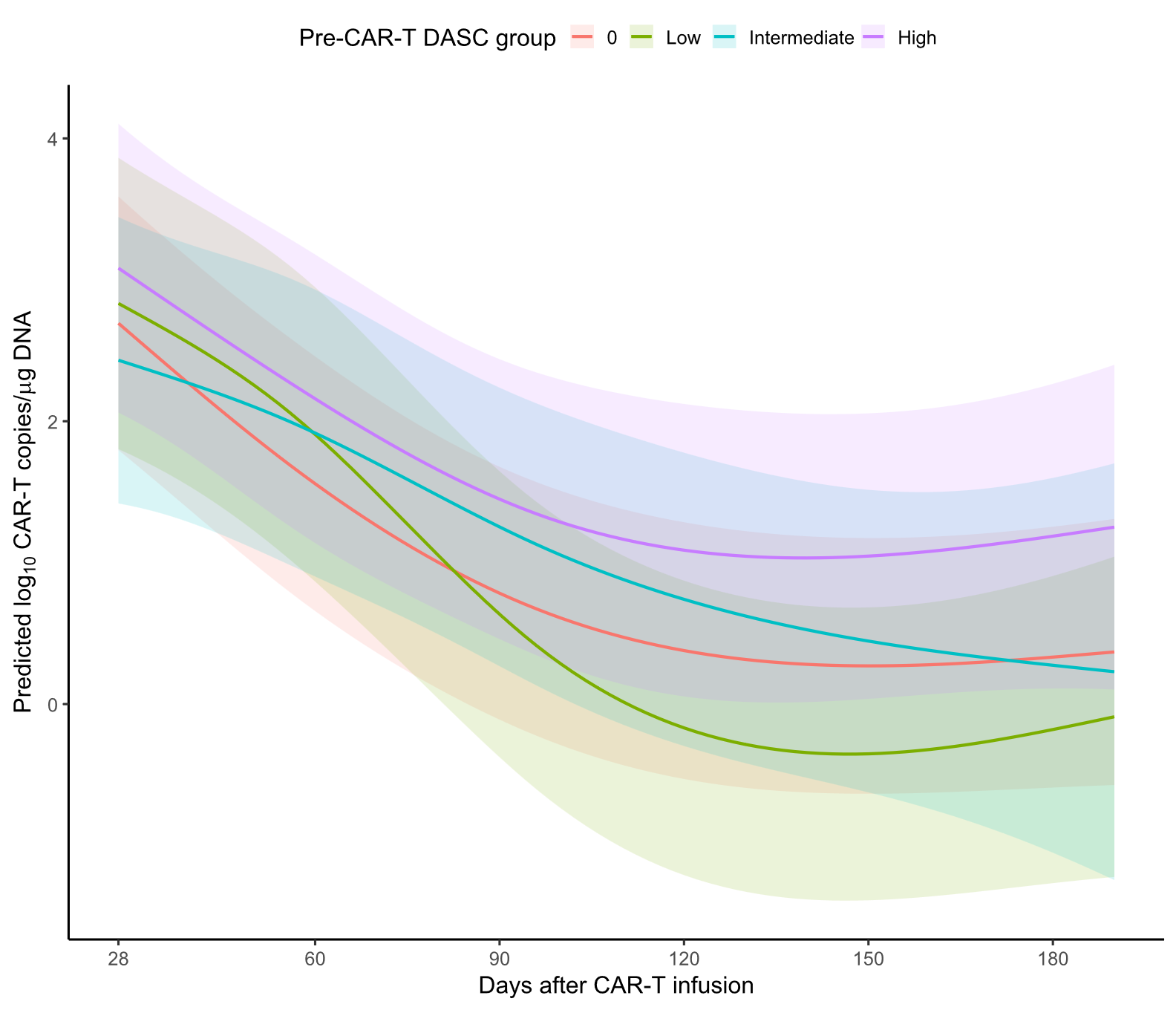

*Predicted longitudinal CAR-T persistence from days 28–190 following CAR-T infusion was estimated using a linear mixed-effects model with natural cubic splines for time and a patient-level random intercept. The model was adjusted for age, underlying hematologic malignancy-CAR-T product, ECOG performance status ≥ 2, prior lines of therapy, pre-lymphodepletion LDH, CAR-T cell dose, and steroid exposure. Solid lines represent model-predicted log_10_ CAR-T transgene copies/μg DNA, and shaded regions indicate 95% confidence intervals. There was a significant difference in longitudinal persistence trajectories between patients in different pre-CAR-T DASC groups (likelihood ratio test for the time-by-exposure interaction: χ² = 20.20, df = 9, P = 0.017).*
